# Host-community turnover tracks clearance of the non-van antibiotic resistome across the oxic-to-methanogenic transition in two full-scale anaerobic digesters

**DOI:** 10.64898/2026.12.01.26369366

**Authors:** Bharat Manna, Min Wang, Naresh Singhal

## Abstract

Anaerobic digestion is the last biological barrier before sewage sludge reaches farmland, so how completely it removes antibiotic resistance genes (ARGs) determines what that land receives. Digestion lowers ARG abundance, but earlier work linked community change to resistome loss by correlation, so host-community turnover and mobile genetic element association have never been separated. Because the available terminal electron acceptor decides which organisms can conserve energy, we treated the oxic-to-methanogenic transition as a filter on host physiology, predicting that resistance genes leave as passengers on the organisms it excludes. Across four stages in two full-scale plants receiving hospital effluent, we tracked electron acceptors, community composition, ARGs against CARD and mobile context in shotgun metagenomes. Redox fell as a step change in both plants, oxygen respiration dropping from about one third upstream to 12.6 and 14.4% as the methanogenic tier rose above 70%. Lineage replacement accounted for roughly two thirds of that shift, and 88 to 95% of the host-assignable resistome sat in washed-out genera, led by *Acinetobacter*, *Escherichia*, *Aeromonas* and *Pseudomonas*. Mobile context predicted removal in neither plant, the association disappearing under abundance matching and changing sign under restriction. ARG abundance fell to under a third of its hospital-effluent value, yet per 16S rRNA gene copy only the non-van resistome declined, because van cluster genes in the surviving anaerobes are three quarters of the residue and confer no glycopeptide resistance without the complete operon. Surveillance that counts them as retained resistance will report persistence in sludge the digester has cleared.

## 1. Introduction

Hospital effluent carries clinically relevant resistance determinants into municipal sewers, where they mix with household and industrial wastewater (Męcik et al., 2024). Wastewater treatment removes 50 to 99% of antibiotic resistance genes (ARGs) from the effluent, while resistant bacteria and their genes accumulate in the sludge (Sonkar et al., 2025). Anaerobic digestion is the last biological process acting on those solids, and the digestate is often applied to agricultural land, where it can increase the abundance of resistance genes in soil (Allegrini and Zabaloy, 2024). What the digester does to the resistome therefore helps determine the resistance burden reaching soil.

Anaerobic communities are often shaped by the availability and redox potential of terminal electron acceptors, because the energy yield of substrate oxidation depends on the acceptor (Cord-Ruwisch et al., 1988); along natural redox gradients, anaerobic respiratory pathways and some reduction genes often become more abundant as oxygen declines (Lipson et al., 2013), although the thermodynamic ladder is not strictly ordered in every system (Chen et al., 2017). A treatment train traverses that range from an aerated works to a methanogenic reactor in a few meters and a few days. Resistome measurements along such trains report large removals, with ARG abundance in a full-scale Seoul plant 1.3 to 2.0 orders of magnitude higher in activated than in digested sludge (Yoo et al., 2020), and a Shanghai sludge line lost 1.47 and 1.60 log copies per gram of *sul1* and *sul2* (Li et al., 2026). At bench scale, anaerobic treatment of domestic wastewater cut ARGs from 198 to 74 ppm (Christgen et al., 2015), and manure digesters cut them by more than 50% at both mesophilic and thermophilic temperatures (Flores-Orozco et al., 2024), while raising a sludge digester from 35 to 55 °C cut the six dominant drug classes by 29.7 to 32.3% (Xu et al., 2020). ARG declines have been associated with shifts in the communities carrying them, since *Proteobacteria* fell from 36.4 to 6.8% once thermophilic operation inactivated their mesophilic hosts (Xu et al., 2020) and full-scale digestion depleted the human-associated genomes carrying much of the clinical resistome (Wirth et al., 2026). Individual genes nonetheless hold their ground, with the macrolide-lincosamide-streptogramin gene *ermF* enriched more than ten-fold in digested sludge, where *ermF* and *macB* together reached 18.22% of 16S rRNA gene abundance, as class 1 integrons rose alongside them (Yoo et al., 2020). Bench digesters fed activated sludge showed no significant reduction at either temperature, with *aadA*, *macB*, *sul1* and *tetM* enriched while other subtypes fell by more than 90% (Zhang et al., 2015). Chemical stress does the same, since antibiotic cocktails (Wolak et al., 2022), triclosan (Fujimoto et al., 2018) and zinc oxide nanoparticles (Pang et al., 2022) each enrich resistance classes during digestion, and composting afterwards still left *mcr-1*, *qacE*Δ*1*, *merA* and *intI1* intact (Lara-Moreno et al., 2026). Total load falls while composition shifts.

The account linking community membership to the available terminal electron acceptors comes from soils, sediments and groundwater, and has not been brought to the digester. Attributions of resistome loss to the host community rest on taxa and genes moving together, measured by Mantel tests, rank correlations and co-occurrence networks (Flores-Orozco et al., 2024; Pang et al., 2022; Xu et al., 2020), or by differential abundance of host genomes (Wirth et al., 2026), which leaves the ecological explanation resting on association. Proximity-ligation metagenomics has since paired resistance genes with host genomes at two full-scale plants, where ESKAPE-related genera carrying plasmid-borne resistance in untreated wastewater were absent from activated sludge and the digester (McCorison et al., 2025), evidence that host turnover contributes to resistome change. How much of the resistome shift the metabolic transition accounts for remains unresolved, because the two have rarely been followed through the same assemblies. The evidence is also thinner than it looks, because the Seoul comparison contrasts two sludge types in one facility (Yoo et al., 2020), the full-scale metatranscriptome covers a single plant (Wirth et al., 2026), and the one four-plant comparison used a seven-gene qPCR panel (Sonkar et al., 2025). What survives is harder to read than a gene count suggests, since resistance that appears to persist may be intrinsic homologues of anaerobic chromosomes, as *vanT* and *vanW* peak in digested sludge with no complete *vanHAX* core and no *Enterococcus* host (Wirth et al., 2026). Whether digestate is a resistance reservoir therefore turns on an annotation decision as much as on the ecology.

We treat the oxic-to-methanogenic transition as an ecological filter and ask what the filter selects on. Our primary hypothesis is that it selects on host physiology, so that organisms unable to conserve energy with the acceptors the digester supplies lose their niche and the clinical resistome leaves with them. One alternative is that selection acts on the genetic vehicle, since reductive conditions raise conjugative transfer of plasmid RP4 up to 8.8-fold between *Escherichia coli* partners (Huang et al., 2022) and transfer frequencies rise in bioreactors treating domestic wastewater as redox potential falls from +195 to −195 mV (Jong et al., 2020), which would let mobile context predict removal independently of host identity. The other is that organisms surviving the transition adjust in place, so that change within persisting lineages carries the metabolic shift.

In this study we analyzed shotgun metagenomes from two full-scale German municipal plants, both receiving hospital effluent, with four samples at each of four stages from that effluent to the anaerobic digester (Schneider et al., 2021, 2020). All measurements come from the same co-assembly within each stage, so the electron-acceptor inventory and the resistome are described in one set of contigs. The two plants are operated independently and provide independent tests. Three predictions follow from that hypothesis, that the acceptor inventory holds flat across the upstream stages and shifts as a step at the digester, that replacement between lineages dominates the redox shift, and that ARG abundance concentrates in the genera whose community share collapses. The vehicle hypothesis predicts instead that ARGs in those genera are enriched for mobile context.

## 2. Materials and methods

### 2.1 Sample data collection

We analyzed paired-end shotgun metagenomic samples from two full-scale municipal WWTPs in Göttingen (WWTP_Gö_) and Greifswald (WWTP_Gw_), Germany, both of which receive hospital effluent together with household and industrial wastewater (Schneider et al., 2021, 2020). Samples were sequenced on an Illumina HiSeq 2500. Four samples (n = 4) were selected at each of four stages (abbreviated S) in both plants: S1, hospital effluent (a storage tank adjacent to the university hospital); S2, WWTP influent; S3, primary sludge; and S4, anaerobic digester (AD) (Schneider et al., 2021, 2020). Where an analysis contrasts upstream with the digester, upstream means the twelve S1 to S3 samples pooled. WWTP samples were collected with an automated flow-proportional sampler over 24 h periods; hospital effluent was sampled manually. Sample names and accessions are listed in Table S1 and Table S2; the raw metagenomes are available in the NCBI Sequence Read Archive (BioProject accession: PRJNA524094).

### 2.2 Metagenomics analysis

Raw reads were quality-trimmed with Trimmomatic v0.39 (Bolger et al., 2014). Trimmed reads were processed with SqueezeMeta v1.5.2 (Tamames and Puente-Sánchez, 2019) in co-assembly mode for each stage. Contigs were assembled with MEGAHIT v1.2.9 (D. Li et al., 2015) and filtered to a minimum length of 200 bp with PRINSEQ (Schmieder and Edwards, 2011). Open reading frames were predicted with Prodigal v2.6.3 (Hyatt et al., 2010), and intergenic regions were additionally screened with a DIAMOND BlastX pass. Taxonomic and functional assignment used DIAMOND (Buchfink et al., 2014) searches against GenBank nr and KEGG (Kanehisa and Goto, 2000). Reads were mapped back to contigs with Bowtie2 (Langmead and Salzberg, 2012), and per-ORF abundance was recorded as TPM and as raw mapped-read counts from the ORF table. Downstream analysis was carried out in R 4.5.1 with SqueezeMeta outputs read through SQMtools v1.7.2 (Puente-Sánchez et al., 2020).

### 2.3 Bioinformatics Analysis summary

Parameter settings, gene-set definitions, thresholds and sensitivity analyses are given in Supplementary Information Text S1. KEGG orthologues for terminal electron acceptor use were assigned to four ordered tiers by module membership, covering 110 detected orthologues across both plants in sixteen modules (Table S3, Section S1.1). Per-orthologue differential abundance used DESeq2 v1.48.2 (Love et al., 2014) and competitive enrichment used fgsea v1.34.2 (Korotkevich et al., 2021) on KEGG modules (Section S1.2). The change in the community-weighted redox index was partitioned by an exact additive decomposition with midpoint weights, run over phyla and again with genera nested within phylum to give three terms, replacement between phyla, reshuffling among genera within a phylum, and change in place, the three reported as percentages of their sum (Section S1.3). Diversity, ordination and PERMANOVA used vegan v2.7.2 (Oksanen et al., 2001), and stage-wise differential abundance used ANCOM-BC2 v2.10.1 (Section S1.4), with species matched against a reference list of clinically relevant taxa (Section S1.5). ARGs were identified with the Resistance Gene Identifier (RGI) v6.0.8 against CARD v4.0.1 (Alcock et al., 2023), quantified as raw counts and as TPM, and additionally normalized to 16S rRNA gene copies as implemented in (Manna et al., 2025) (Table S4, Sections S1.6 and S1.7). Mobile context came from mobileOG-db (Brown et al., 2022) searched by DIAMOND v2.2.5, geNomad v1.12.0 and IntegronFinder v2.0.6, and each ARG ORF was assigned a host genus (Sections S1.8 and S1.9). Loss of aerobic capacity was tested under three denominators, of which abundance per 16S rRNA gene copy is the most conservative. Controls and the choices fixed before the fractions were compared are listed in Section S1.10, lineage-adjusted comparison being established practice for a compositional confounder (Earle et al., 2016).

## 3. Results and Discussion

### 3.1 The genomic redox spectrum of the treatment train

Describing anaerobic digestion as the terminal and most reducing stage of a treatment train assumes redox conditions fall progressively from the sewage entering the works to the digester. Whether they do determines where selection on the hosts of resistance genes could be looked for, since a train descending gradually offers no boundary to test against, whereas one that drops at a single point predicts that community turnover and any loss of resistance genes concentrate at that boundary. We therefore assigned orthologues of sixteen KEGG modules for dissimilatory reduction of an inorganic terminal electron acceptor to four ordered tiers from oxygen to carbon dioxide, recovering 108 marker genes in WWTP_Gö_ and 104 in WWTP_Gw_ (Table S3, Text S1), and followed their composition across the four stages of both plants (Figure 1a). In WWTP_Gö_, oxygen respiration held 33.8, 32.4 and 34.5% of electron-acceptor genes at S1 to S3 before falling to 12.6% at S4, while the acetogenesis and methanogenesis tier rose from 36.2, 31.4 and 32.0% to 75.1%. Similarly, WWTP_Gw_ held oxygen respiration at 29.0, 31.0 and 31.0% upstream against 14.4% in the digester as the most reducing tier rose from 43.4, 35.4 and 34.8% to 70.1%. Since the three upstream stages are flat to within their sample spread while the digester sits far outside it, the reducing conditions arrive as a step change, and any organism on both sides of it must already respire at the reducing end of the ladder.

**Figure 1.**
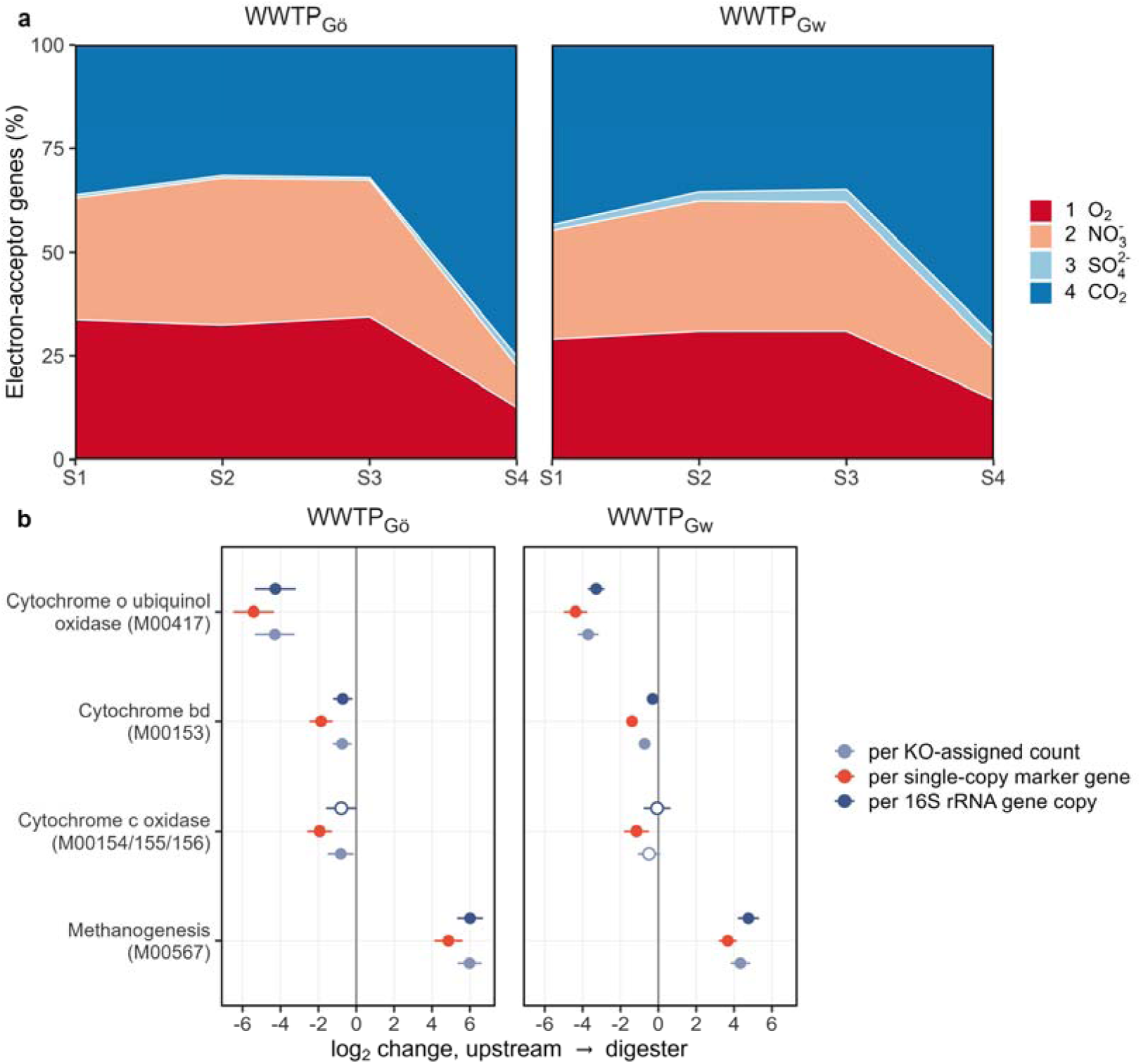
Electron-accepting gene inventory across the train in two full-scale plants. (a) Tier composition of terminal-electron-acceptor marker genes (percentage of electron-acceptor genes) at four stages of WWTP_Gö_ and WWTP_Gw_, mean of four samples; tiers run from oxygen through nitrate and sulfate/elemental sulfur to carbon dioxide (Table S3). (b) Upstream-to-digester change for three aerobic terminal oxidases and methanogenesis, as log_2_ fold change with 95% confidence intervals under three denominators.

On a simple thermodynamic ladder, the rungs between oxygen and methane would expand as oxygen was exhausted, since each acceptor yields less free energy per electron transferred than the one above it (Schink, 2006). Nitrate-reducing capacity did expand while oxygen respiration held steady, rising from 29.3% of electron-acceptor genes at S1 to 35.5% at S2 in WWTP_Gö_ and from 26.1 to 31.4% in WWTP_Gw_, but it collapsed at the digester to 10.0 and 12.3% alongside oxygen instead of taking over from it. By contrast, sulfate and elemental sulfur reduction together formed the only intermediate tier standing higher in the digester than at the inlet, and they remained small there at 2.3 and 3.1% of electron-acceptor genes. Because the intermediate rungs are lost at the same stage as oxygen instead of absorbing the respiration that leaves it, the two ends of the train hold two metabolic strategies with very little in between, the inventory an exchange of organisms produces.

Composition alone cannot separate a lost gene set from one diluted by the methanogenic tier, so we repeated the aerobic comparison under three denominators (Figure 1b, Text S1). Abundance per 16S rRNA gene copy is the most conservative, returning the smallest apparent loss for each aerobic target in both plants (B. Li et al., 2015). On that denominator, cytochrome o ubiquinol oxidase retained only 8.6% of its upstream abundance per 16S copy in WWTP_Gö_ (p = 2.9e-06) and 10.1% in WWTP_Gw_ (p = 4.2e-09), whereas cytochrome bd, the high-affinity oxidase that supports respiration at low oxygen tension, retained 61.0 and 80.5% (p = 0.010 and p = 0.0078) (D’Mello et al., 1996). Methanogenesis rose 65.8 and 26.0-fold on the same denominator, confirming that the normalization recovers the expected direction for a gene set known to be gained. Cytochrome c oxidase, however, retained 58.2 and 87.9% (p = 0.051 and 0.84), so its apparent decline did not survive the change of denominator and we make no claim about it. The oxidase almost completely lost is therefore the low-affinity enzyme that only a well-aerated environment supports.

### 3.2 The digester gains one coherent anaerobic carbon economy

The electron-acceptor inventory describes only the terminal step of metabolism, so the question is whether the rest of the repertoire moves with the redox step. Enrichment scores for the 300 KEGG modules testable in both plants correlated at rho = 0.850 (p = 4.7e-85) with 84.3% agreement in sign (Figure 2a, Text S1), and 46 modules in WWTP_Gö_ and 31 in WWTP_Gw_ reached significance between hospital effluent and the digester, of which all 23 significant in both plants were enriched toward the digester, so one plant’s module behavior predicts the other’s. Even so, gene-label permutation treats module members as independent draws, whereas orthologues rise and fall with their genome’s abundance, so the adjusted p values are anti-conservative and a module can score high because its carrier bloomed. That dependence is itself what selection acting on hosts would produce, so this section rests on agreement between two independently operated plants and treats each plant’s p values as supporting detail.

**Figure 2.**
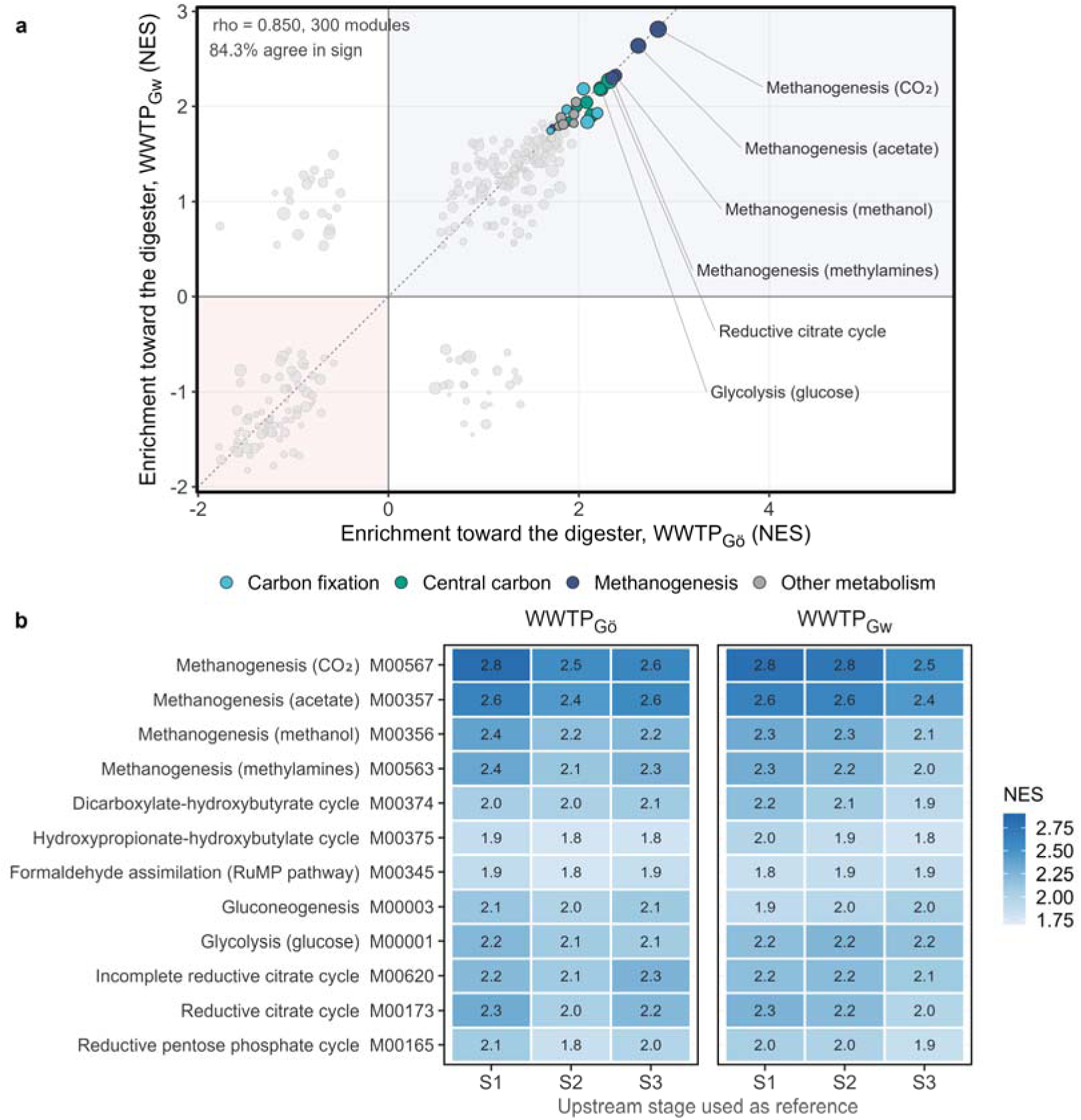
Module-level functional reorganization at the digester in two full-scale plants. (a) Normalized enrichment scores for every KEGG module testable in both plants, S1 versus S4, plotted WWTP_Gö_ against WWTP_Gw_; point size gives the number of detected orthologues, fill the functional class of modules significant in both plants (Benjamini-Hochberg p < 0.05), gray points not significant in both, the dashed line equality and shaded quadrants sign agreement. (b) The twelve modules significant in both plants across all three upstream contrasts, enrichment score printed per cell.

The modules gained at the digester describe one coherent anaerobic carbon economy. The strongest enrichments were the four methanogenesis routes, the carbon dioxide route reaching normalized enrichment scores of 2.83 and 2.81 and the acetate route 2.62 and 2.64, followed by the reductive citrate cycle at 2.32 and 2.27 and three further carbon-fixation cycles including the Calvin and dicarboxylate-hydroxybutyrate cycles. In addition, glycolysis and gluconeogenesis were enriched at 2.23 and 2.19 and at 2.13 and 1.91, placing central carbon metabolism in the same direction. Twelve of these modules held their enrichment against all three upstream stages in both plants (Figure 2b), so the gain does not depend on which upstream community serves as the comparator, which is the threshold behavior the tier inventory showed in Section 3.1. Together they describe organisms that fix carbon dioxide and dispose of their electrons as methane, the metabolism the digester’s reducing conditions make energetically possible.

The depleted side behaved differently, and the asymmetry is itself informative. Nine modules were significantly depleted in WWTP_Gö_ and three in WWTP_Gw_, and none was depleted in both plants (Figure S1). Cytochrome o ubiquinol oxidase headed the WWTP_Gw_ list at a normalized enrichment score of -1.83 and an adjusted p of 0.0039, while NADH:ubiquinone oxidoreductase appeared in WWTP_Gö_ at -1.77, so aerobic respiratory machinery sits on the depleted side of each plant without being the same module in both. The oxidase missed the threshold in WWTP_Gö_, reaching only -1.48 at an adjusted p of 0.12 on the four orthologues detected there, yet it is the same enzyme whose abundance per 16S rRNA gene copy fell to 8.6 and 10.1% of its upstream value at p of 2.9e-06 and 4.2e-09. The explanation is statistical, since a gene set that shrinks inside a pool being simultaneously rebuilt has fewer ranked members to carry a signal, so enrichment testing loses power on the losing side and the targeted per 16S comparison of Section 3.1 is the stronger evidence of loss, leaving the module-level result as agreement on the gain alone.

One feature of the depleted set bears on the resistome even though it does not replicate. Three multidrug efflux modules, AdeABC, AcrEF-TolC and BpeEF-OprC, were depleted in WWTP_Gö_ at normalized enrichment scores between -1.59 and -1.63, while no efflux module moved detectably in WWTP_Gw_ (Figure S1), and all three are chromosomal systems of the Gram-negative genera that dominate upstream. Because these modules are host-specific, their depletion in one plant reads most simply as the departure of the organisms encoding them, and we report it as a single-plant observation. The digester thus emerges as a reactor rebuilt around carbon dioxide reduction, beyond the physiology of the aerobic and facultative organisms upstream.

### 3.3 Lineage replacement accounts for the redox shift

A gene inventory records what capacity is present without saying who carries it, so the step change could come from resident organisms switching repertoire or from different organisms occupying the reactor, and only the first requires continuity of the dominant taxa across S3 and S4. *Proteobacteria* held 51.1 to 62.1% of classified reads upstream in WWTP_Gö_ and 39.8 to 56.9% in WWTP_Gw_ before falling to 19.5 and 19.9% in the digester (Figure 3). What took their place had no measurable upstream source, since *Spirochaetes*, *Thermotogae*, *Chloroflexi*, *Euryarchaeota*, *Candidatus Cloacimonetes* and *Candidatus Sumerlaeota* together made up 27.7% of classified reads at S4 in WWTP_Gö_ against a largest upstream share of 0.3%, and *Chloroflexi* alone reached 15.1% at S4 in WWTP_Gw_ against at most 2.1% upstream. Because between a quarter and a third of the digester community is undetectable upstream, the taxonomic continuity an in-place metabolic switch would require is absent.

**Figure 3.**
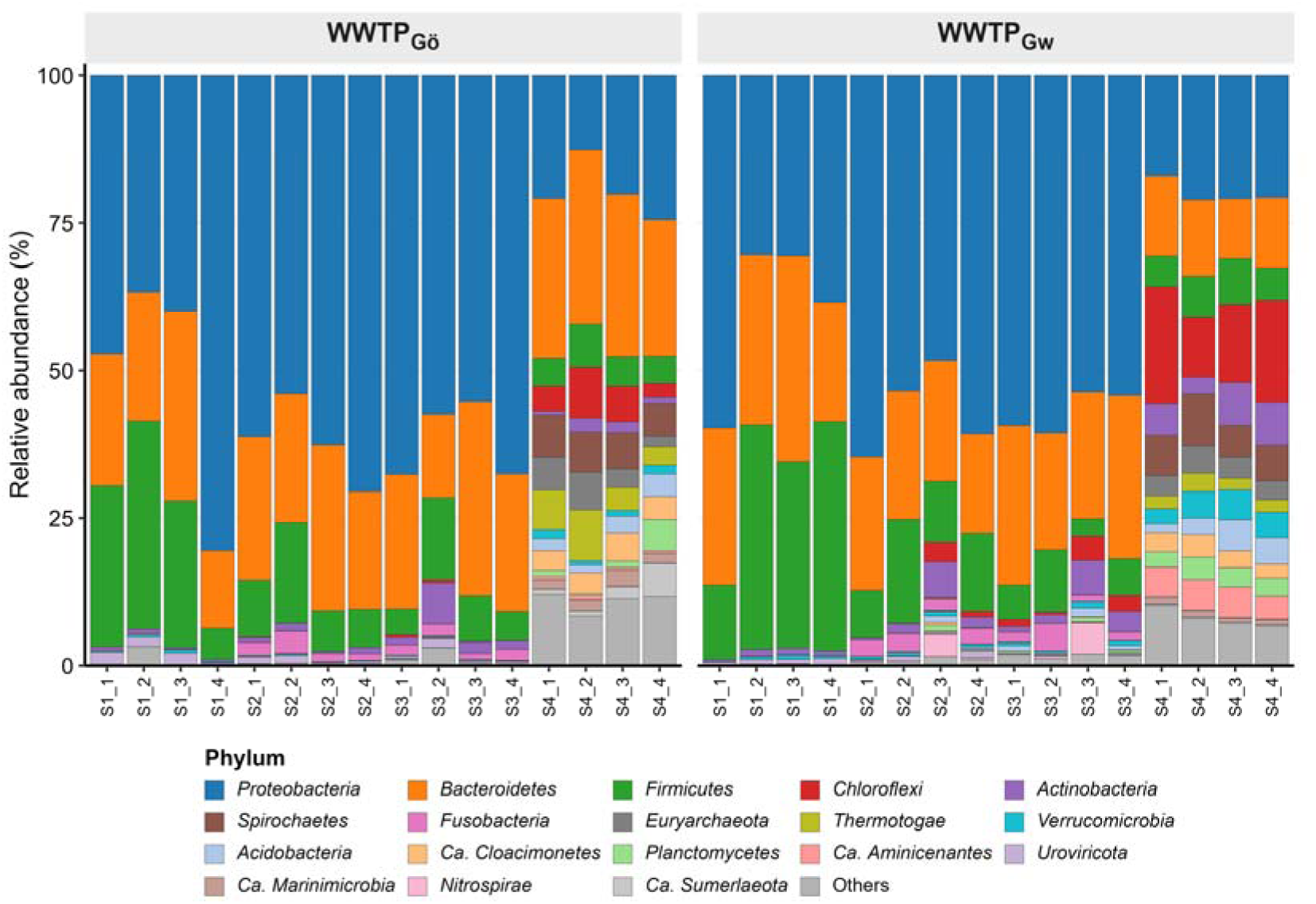
Phylum-level community composition across four stages in two full-scale plants. Stacked bars give mean percentage of classified reads per phylum (four samples) for WWTP_Gö_ and WWTP_Gw_. Stages are S1 hospital effluent, S2 works influent, S3 primary sludge and S4 digester. Eighteen phyla shown (union of the fifteen most abundant per plant), the rest pooled.

The organisms that matter clinically went the same way. Of the 292 species-level pathogens screened (Text S1), 41 were testable in WWTP_Gö_ and 56 in WWTP_Gw_, the digester differed from at least one upstream stage for 30 and 45 of them, and *Escherichia coli*, *Klebsiella pneumoniae* and *Acinetobacter baumannii* were each depleted relative to hospital effluent by 4.39 to 7.02 natural-log units at q below 4e-05 (Figure S2). On the arriving side, *Chloroflexi* reached three times the digester abundance in WWTP_Gw_ that it did in WWTP_Gö_ while *Thermotogae* did the reverse, so which anaerobes took over differed between plants. Both plants nonetheless replaced a *Proteobacteria*-dominated upstream community with strict anaerobes and methanogens in which no single phylum held much more than a fifth. In addition, phylum-level Shannon diversity rose from near 1.1 upstream to 2.59 in the WWTP_Gö_ digester and from under 1.4 to 2.67 in WWTP_Gw_ (Kruskal-Wallis p = 0.034 and 0.012, Figure S3), and stage accounted for 76.1 and 86.9% of the variance in Bray-Curtis dissimilarity (adonis2 F = 12.75 and 26.52, p = 0.001 over 999 permutations). What replicates is therefore the ecological outcome, an even and strictly anaerobic community, while the taxa filling that role are interchangeable between reactors.

Because composition and capacity derive from the same assemblies, every electron-acceptor gene can be attributed to the contig carrying it, naming the organisms behind the transitions of Sections 3.1 and 3.2. Specifically, *Methanoculleus* moved from undetectable to 5.6% of tier-assigned gene abundance in WWTP_Gö_ and from 0.05 to 22.0% in WWTP_Gw_, and *Methanothrix* from 0.04 to 5.0% and from 0.09 to 7.5%. Since these genera carry methanogenesis genes and little else on the acceptor ladder, their arrival accounts for most of the gain in the most reducing tier, so the methanogenic capacity of the digester arrived with its hosts and was not assembled within the resident community.

The departing side of the exchange is the side with clinical relevance, and it was consistent between plants. *Acidovorax* fell from 8.4 to 0.4% of tier-assigned abundance in WWTP_Gö_, *Aliarcobacter* from 9.1 to 0.05%, *Acinetobacter* from 6.7 to 1.1%, *Pseudomonas* from 4.3 to 0.01% and *Aeromonas* from 3.8% to below 0.01%, with *Comamonas*, *Flavobacterium* and *Providencia* following, and WWTP_Gw_ losing the same genera. Although which genus dominates upstream differs between plants, the digester excluded all of them. In both plants an aerobe was the most retained and fermenters the most depleted, so exclusion reflects immigration with the feed without establishment, a mechanism these data do not test directly (Dottorini et al., 2021).

Separating organisms that changed from organisms that exchanged places needs an exact decomposition, which a midpoint-weighted partition of the community-weighted tier index provides. A control restricted to persistent phyla cannot answer the same question, because *Euryarchaeota*, which contributes most of the gain, is detectable upstream at only 0.13 and 0.25% of tier-assigned abundance, so a floor above those values removes it together with 65 and 68% of the positive between-lineage term (Figure S4). Run over the full community, replacement between phyla accounted for 65.1% of the shift in WWTP_Gö_ and 69.5% in WWTP_Gw_ and reshuffling among genera within a phylum for a further 10.7 and 5.2%, leaving 24.2 and 25.3% attributable in principle to lineages changing in place (Figure S5, Text S1). A lineage absent upstream, however, has no earlier value to have changed from, so its whole contribution falls in the between-lineage term by construction. That remaining quarter invites an adaptation story the data cannot support, since genus assignment failed for 82.3 and 58.7% of tier-assigned counts in the two digesters and 96 and 97% of the within-lineage term sits inside those unresolved bins, where adaptation and unnamed replacement are indistinguishable (Figure S6). Taken together, replacement is sufficient to explain the redox transition, while adaptation in the survivors remains unmeasured at the resolution these assemblies provide.

### 3.4 The declining resistome sits almost entirely in washout genera

Anaerobic digestion is known to lower resistance gene abundance without a demonstrated mechanism, and Section 3.3 supplies one to test, since the genera that left these trains are those clinical surveillance associates with acquired resistance. Summed ARG abundance in transcripts per million (TPM) fell to 0.285 of its S1 value in WWTP_Gö_ and to 0.308 in WWTP_Gw_ by the digester, significant in both plants (Kruskal-Wallis p = 0.0045 and 0.0076, Figure 4a) (Wang et al., 2024). Gene-level testing then separates that decline into a large cleared set and a small residue, with 142 AROs significantly lower in the WWTP_Gö_ digester than in hospital effluent against 28 higher, and 136 against 33 in WWTP_Gw_ (Figure S7). The two fractions differ in host phylum, the cleared set sitting 81.6 and 73.9% on *Proteobacteria* while the residue spreads across anaerobic lineages with none above a quarter (Figure S8). The decline replicates across two independent trains and coincides with the threshold of Section 3.1 and the replacement reported there, the minimum condition for treating all three as one event.

**Figure 4.**
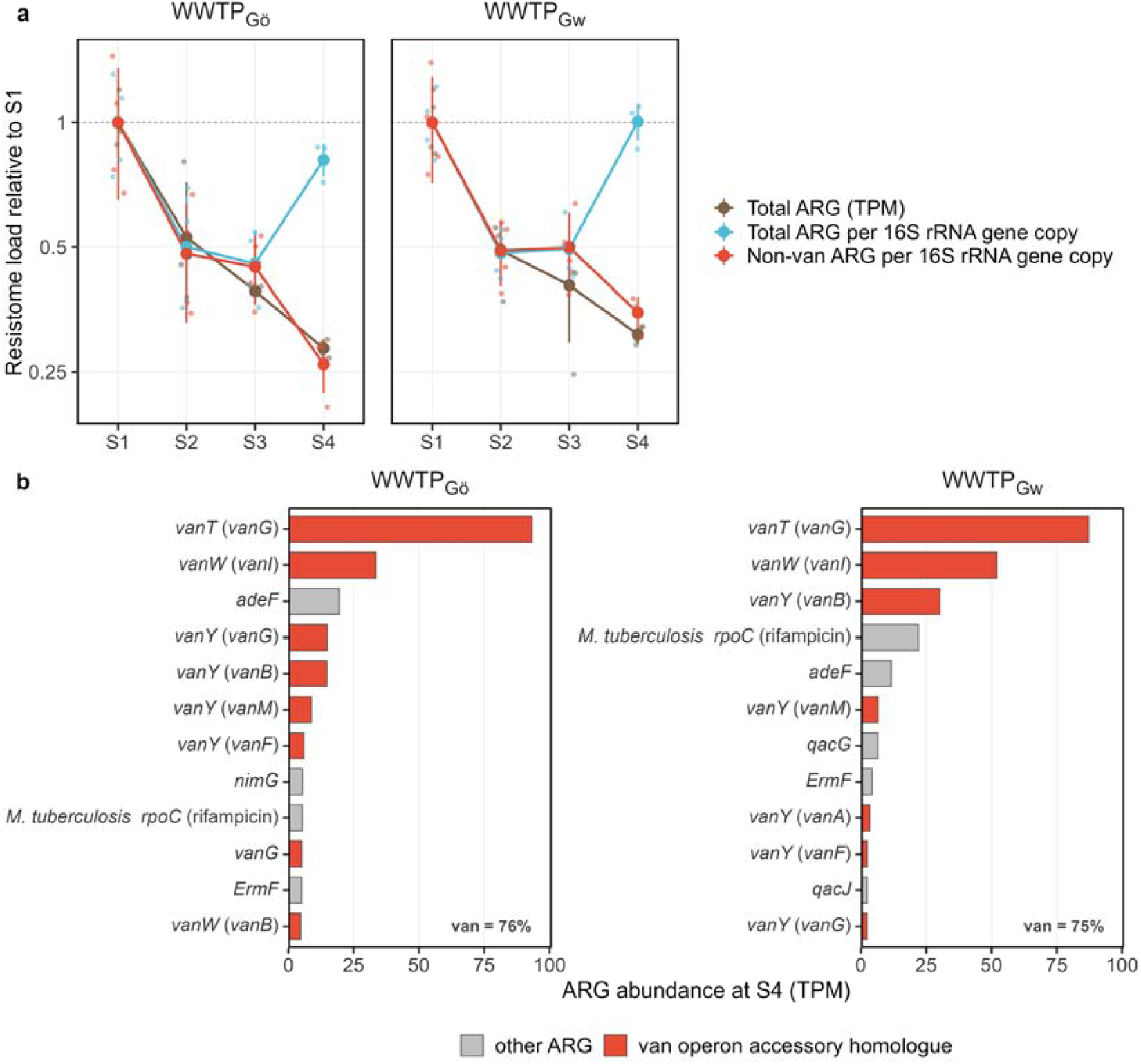
Resistome load along the train and the residue in the digester. (a) Summed ARG abundance relative to S1 under three denominators, TPM, per 16S rRNA gene copy, and per 16S copy excluding van cluster genes; points are four samples per stage, error bars one standard deviation. (b) The twelve most abundant ARGs in each digester (TPM), colored by van-cluster status, with the van share of S4 ARG abundance annotated.

Coincidence in position is weak evidence, so we assigned each ARG to its host genus and classified those genera by what became of their community share. Of the ARG abundance assignable to a named host genus (Text S1), 95.0% in WWTP_Gö_ and 88.0% in WWTP_Gw_ sat in genera whose share fell at least fourfold at the digester, against 3.0 and 6.3% in genera that persisted and 2.0 and 5.7% in genera that arrived. The washout class held 144 and 128 genera, the persisting and arriving classes 49 and 53. Resolved by stage, the digester contributed 0.5% of the ARG abundance of washout genera in both plants, against 8.1 and 21.0% for persisting genera and 77.1 and 81.0% for arriving genera, and washout genera held 98.5 and 99.8% of the assignable resistome lost between the upstream stages and the digester. Because class is assigned on community share while the contrast is measured on ARG abundance, the result does not restate the classification, so replacement of host taxa accounts for most of the attributable resistome reduction.

The identity of the carriers closes the loop with the metabolic analysis. *Acinetobacter* was the largest single carrier in both plants, and the other major carriers in both were *Escherichia*, *Aeromonas*, *Pseudomonas*, *Aliarcobacter*, *Comamonas*, *Acidovorax*, *Bacteroides* and *Faecalibacterium* (Figure 5). Most are aerobic or facultative genera whose electron-acceptor genes disappeared from the digester in Section 3.3, and what they share is an inability to conserve energy with the acceptors the digester supplies, so resistome removal and the reorganization of electron-accepting metabolism describe one ecological event.

**Figure 5.**
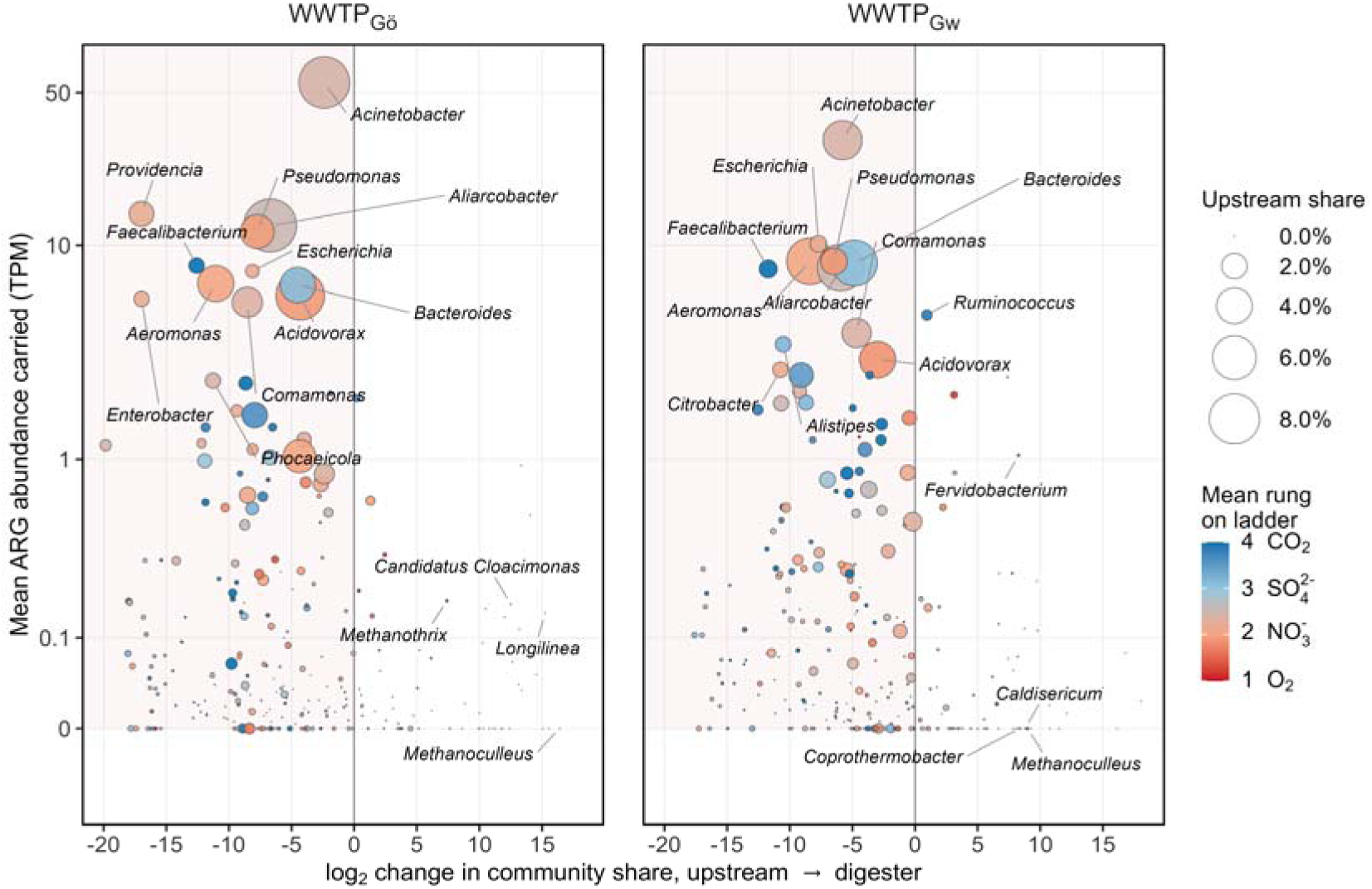
Genus-level exchange at the digester against the resistome each genus carries. Each point is one genus, positioned by the log2 change in its community share from the upstream stages to the digester and by the mean ARG abundance it carries (TPM); point size gives upstream share, fill the mean electron-acceptor tier of its assigned genes. Shares use a pseudocount of 3.7e-09 (half the smallest non-zero share), so extreme horizontal positions are not measurements. The vertical axis is the mean across all sixteen samples of that plant, so it is not stage-resolved, and TPM is a within-sample share, so the axis averages those shares and does not add them. The log axis adds 1/16 TPM before scaling, which compresses spacing near the zero tick.

This inference covers the matched fraction of the resistome and no more. Only 38.0% of ARG abundance in WWTP_Gö_ and 33.7% in WWTP_Gw_ could be assigned to a named genus appearing in the functional tables, so roughly two thirds sits on ORFs whose host is unresolved, and because that fraction is enriched for short and poorly assembled contigs it is unlikely to be taxonomically random.

### 3.5 The residue in the digester is the intrinsic background of its own anaerobes

Because the digester community differs so completely from the one upstream, a fold change in relative abundance carries as much of the denominator as of the measurement, so we repeated the comparison per 16S rRNA gene copy, which anchors ARG abundance to genome equivalents (B. Li et al., 2015). After van genes were excluded, the resistome fell to 0.261 of its S1 value in WWTP_Gö_ and 0.347 in WWTP_Gw_, significant in both plants (Benjamini-Hochberg adjusted p = 0.034), whereas the total resistome per 16S copy held at 0.812 and 1.006 with no detectable difference between S1 and S4 (adjusted p = 0.58 and 1.00, Figure 4a). Two opposing movements produce that flat total, since van genes rose 4.4-fold in WWTP_Gö_ and 3.9-fold in WWTP_Gw_ on the same denominator. The average digester genome therefore carries about as many ARG hits as the average influent genome but far fewer non-van hits, so what those residual hits are decides whether the digestate is a resistance reservoir.

The residue is dominated by a single gene family, and its interpretation changes the conclusion. Van cluster genes accounted for 75.9% of S4 ARG abundance in WWTP_Gö_ and 75.2% in WWTP_Gw_ across the fourteen AROs matching a van family (Figure 4b), and no van ORF in either digester carried an *Enterococcus* host assignment, a genus excluded on contigs holding 84 and 74% of digester van abundance though assigned *vanA* and *vanB* upstream in both plants. These genes occur as intrinsic chromosomal components of anaerobic *Firmicutes* and their relatives, and no single van gene confers glycopeptide resistance without the rest of the operon, so counting them as retained resistance changes a cleared resistome into a persistent one (Kardos et al., 2024). Our evidence is the absence of a complete operon, since contigs carrying a functionally complete operon fell from four and six at S1 to none in either digester, a contig-level count that cannot see an operon split across contigs. Without a phenotypic test we cannot exclude a resistance function for these genes, but treating them as acquired resistance is unsupported here. Once they are set aside, what remains at S4 is small and taxonomically unlike the resistome entering the works, consistent with the digester output carrying the intrinsic background of its own anaerobic community (Maza-Márquez et al., 2026).

The most widely assumed explanation for differential ARG removal is the genetic vehicle, so we tested mobile context explicitly against the host classification of Section 3.4 (Ju et al., 2019). A comparison fixed before analysis, whether ARGs in washout genera were more often in mobile context, returned an odds ratio of 1.61 (95% confidence interval 1.04 to 2.57, p = 0.027) in WWTP_Gö_ and 0.95 (0.68 to 1.36, p = 0.795) in WWTP_Gw_, so it failed to replicate. Beyond this, stratifying on upstream abundance, which removes the confounding between genus commonness and mobile-context resistance, returned 1.18 (p = 0.642) and 1.19 (p = 0.484, Text S1), and restricting to the most abundant genera reversed the direction to 0.39 (p = 0.080) and 0.56 (p = 0.042, Figure S9). An association that disappears under matching and changes sign under restriction is no reliable evidence of an effect, so mobile context was not a useful predictor of removal in either plant, and the selection we can resolve acts on the host organism, leaving the role of the element undetermined.

### 3.6 Anaerobic digestion as a filter on host physiology

The six analyses describe one process acting at one point in the train, where the electron-accepting inventory, the metabolic repertoire and the community all change together, and the most parsimonious reading is that anaerobic digestion lowers the non-van resistome by replacing the community carrying it, the resistance genes traveling as passengers on a selection that operates on energy metabolism. This reading covers the resolvable resistome, since host assignment succeeded for about one third of ARG abundance.

Calling the digester an ecological filter becomes a mechanistic claim under this reading, because the property selected is identified and measured, and two results constrain how the filter works. Mobile genetic context did not predict removal at the level of host genus, so these data give no support for the filter acting on the vehicle carrying a resistance gene, and the within-lineage component could not be resolved at the taxonomic depth available, so physiological adjustment in surviving populations remains unmeasured. Neither result excludes its mechanism, and together they leave one axis the data can speak to, the ability to conserve energy with the electron acceptors the digester supplies, which may be why removal was so consistent in two plants that differed considerably upstream.

This extends a thermodynamic expectation toward an endpoint applied work has not pursued. Studies along natural redox gradients have reported enrichment of reduction-related genes with depth in Arctic peat, read as selection for organisms able to persist under prolonged anoxia (Lipson et al., 2013), without following the functional transition through to a human health endpoint. Tracking it instead in engineered reactors and attaching it to the fate of resistance genes connects a biogeochemical expectation to a treatment outcome whose boundary conditions are set by operators and are therefore open to deliberate change.

What the filter responds to determines which operational levers could matter. Because removal tracked host identity while gene context did not predict it, strategies aimed at mobile elements find no support here, and because redox was the axis of replacement without being a variable we manipulated, these data do not support a target redox setpoint either. They do support that the conditions excluding aerobic and facultative lineages are the conditions that lower the non-van resistome, so any operating change letting those lineages survive the digester should be expected to carry their resistome with them. Specifically, sludge recirculation, short hydraulic retention and oxygen ingress are the obvious candidates for testing that expectation (Guo et al., 2021).

### 3.7 Limitations

Redox potential was not measured, so each regime is inferred from a gene inventory that records metabolic potential without establishing activity. In addition, operating temperature and solids retention time were not reported for either plant, so neither can be excluded as a contributor. Selection and washout, moreover, remain entangled, because an organism that cannot respire the available acceptors also fails to grow and washes out, so separating them needs retention time to vary independently of redox. Genus assignment failed for 82.3 and 58.7% of tier-assigned counts in the two digesters and for roughly two thirds of ARG abundance, so host-level attribution covers the resolvable fraction only and within-lineage change stands as an upper bound. All abundances are DNA-based and relative, so transcription was not measured and feed DNA from cells that never grew is counted with the rest. Finally, two plants cannot establish how general the pattern is, and the pipeline releases differed between them, limiting precision within gene families.

## 4. Conclusions

The resistance genes that left these two digesters traveled as passengers on selection against their hosts. Replacement between lineages accounted for roughly two thirds of the redox shift, and the departing genera, led by *Acinetobacter*, *Escherichia*, *Aeromonas* and *Pseudomonas*, carried 88 to 95% of the host-assignable resistome. By contrast, mobile genetic context was not a useful predictor once upstream abundance was matched. Crucially, per 16S rRNA gene copy the non-van resistome fell to a quarter to a third of its upstream value, while the total held steady because van cluster genes make up roughly three quarters of what remains and confer no glycopeptide resistance without the complete operon. As a result, surveillance that counts them as retained resistance will report persistence in sludge that has been cleared. Anaerobic digestion is counted on as the last biological barrier before sludge reaches farmland, and these results make that barrier conditional on how completely it excludes the lineages carrying resistance.

## Data Availability

All data produced in the present study are available upon reasonable request to the authors

## Data Availability

Data will be made available on request.

## Author information

### CRediT authorship contribution statement

**BM**: Conceptualization, Investigation, Methodology, Formal Analysis, Visualization, Writing - original draft. **MW**: Writing - review & editing. **NS**: Conceptualization, Resources, Writing - review & editing.

### Notes

The authors declare no competing financial interest.

## Acknowledgment

The authors acknowledge the use of New Zealand eScience Infrastructure (NeSI) high-performance computing facilities as part of this research.

