## Supporting Information for "Host-community turnover tracks clearance of the non-van antibiotic resistome across the oxic-to-methanogenic transition in two full-scale anaerobic digesters"

*Corresponding authors: bharat.manna@vit.ac.in; n.singhal@auckland.ac.nz


#### Contents


Text S1. Supplementary methods.

Table S1. $WWTP_{Gö}$ samples and sequence read archive accessions.

Table S2. $WWTP_{Gw}$ samples and sequence read archive accessions.

Table S3. Terminal electron acceptor marker genes assigned to the four-tier redox ladder.

Table S4. ARG abundance normalized to 16S rRNA gene copies, by treatment stage.

Figure S1. KEGG modules significantly depleted toward the digester in each plant.

Figure S2. Differential abundance of clinical pathogens between the anaerobic digester and each upstream stage.

Figure S3. Alpha and beta diversity of the phylum-level community by treatment stage.

Figure S4. What a persistent-phylum control disqualifies.

Figure S5. Exact decomposition of the upstream-to-digester shift in the community-weighted redox tier index.

Figure S6. Taxonomic resolution behind the within-lineage term.

Figure S7. Gene-level change in the resistome between hospital effluent and the digester.

Figure S8. Host phylum of the cleared and residual resistome.

Figure S9. Mobile genetic context does not predict which host genera are removed.

### Text S1. Supplementary methods.

This text gives the parameter settings, module and orthologue assignments, decision rules and sensitivity analyses behind the analyses summarized in Section 2.3 of the main text. Sections below are ordered as the analysis runs.

#### S1.1 Tier assignment of electron-acceptor marker genes

A KEGG module was admitted to the ladder on one criterion, that it describes dissimilatory reduction of an inorganic terminal electron acceptor. That criterion excludes assimilatory reduction, modules marking the electron-donor side of a redox couple, non-terminal electron transport and organic acceptors. Sixteen modules met it. KEGG provides no module for dissimilatory Fe(III) or Mn(IV) reduction meeting this criterion, so no metal-reducing rung is included; dedicated tools exist because standard KEGG annotation does not cover iron redox (Garber et al., 2020). Tier 1 took M00153, M00154, M00155, M00156, M00416 and M00417; tier 2 denitrification (M00529) and dissimilatory nitrate reduction to ammonium (M00530); tier 3 sulfate and elemental sulfur reduction (M00596, M00986); and tier 4 acetogenesis and methanogenesis (M00377, M00422, M00356, M00357, M00563, M00567).

The two nitrate modules share the nitrate reductases K00370, K00371, K00374, K02567 and K02568, which gene content cannot partition between them, so the two were pooled on one rung. Orthologues linked to modules on more than one rung were resolved to the most reducing rung, which after pooling moved no orthologue between rungs. The map covers 110 detected orthologues and is held in a single shared definition sourced by every downstream script (Table S3). Tier composition per sample is the percentage of tier-assigned counts falling in each tier, averaged over the four samples per stage. Loss of aerobic capacity was estimated as $\log_2$ changes between the pooled upstream stages and S4 with 95% confidence intervals, under each of the three denominators defined in Section S1.10.

#### S1.2 Module-level functional enrichment

Per-orthologue differential abundance used DESeq2 v1.48.2 on KO-level raw counts with design ~stage and S4 as the reference level, after removing orthologues detected in fewer than 2 of the 16 samples. Competitive enrichment used fgsea v1.34.2 with minimum set size 3, maximum set size 300 and eps = 0, ranked on the negated Wald statistic so that a positive normalized enrichment score denotes enrichment toward the digester, with significance at Benjamini-Hochberg adjusted p below 0.05. Inference was confined to the module collection. KEGG level 3 enrichment was computed but not interpreted, and level 2 was not tested, because a single category at those levels pools reactions running in opposite directions and cancels the contrast. Agreement between plants was summarized by Spearman correlation of the enrichment scores and by the percentage agreeing in sign. A consensus module was defined as one significant in both plants in all three upstream contrasts with the same sign throughout. For display only, modules were grouped into methanogenesis, carbon fixation, central carbon metabolism, respiration and efflux by keyword on the KEGG module name. KEGG modules are defined as complete functional units within a single organism, whereas a module recovered from a metagenome is complete across the community, so a module can be scored as present and enriched with no single genome carrying it end to end. Median-of-ratios normalization in DESeq2 assumes that most features are unchanged, an assumption strained by the community turnover at the digester; enrichment uses only the ordering of the Wald statistic, and a size-factor error acts as a near-constant shift in log space, so the ranking is less sensitive to this than the individual fold changes are. This was not tested.

#### S1.3 Decomposition of the redox index

The community-weighted redox index is I = sum(w x v) over lineages, where w is a lineage's share of tier-assigned counts and v is its mean tier. The change from the pooled upstream stages to S4 was partitioned into a within-lineage term, sum(mean-w x change in v), and a between-lineage term, sum(mean-v x change in w), where mean-w and mean-v are the averages of the upstream and S4 values. Group-level w is the mean of the per-sample shares, so no single sample's sequencing depth dominates, while v is the count-weighted mean tier pooled over that group's samples. Midpoint weights are the symmetric choice, treating the two states identically, and the only one that leaves no interaction term: with upstream or digester weights alone, the product of the two changes is unassigned. The two terms therefore sum to the observed change exactly, term by term, and the script halts if the identity fails to 1e-9. Per-lineage contributions are reported on the index centered at its mean.

$$I = \Sigma_i \; w_i \, v_i$$

$$\Delta I = \Sigma_i \; \bar{w}_i \, (v_{i,S4} - v_{i,up}) + \Sigma_i \; \bar{v}_i \, (w_{i,S4} - w_{i,up})$$

$$\bar{w}_i = ½(w_{i,up} + w_{i,S4}), \quad \bar{v}_i = ½(v_{i,up} + v_{i,S4})$$

A lineage with no tier-assigned counts upstream has no upstream v, so its within term is set to zero and its whole effect falls in the between term. Under the alternative convention, scoring absence as tier 1, the between-lineage term of the two-term phylum partition moves from 61.4 to 60.2% of the observed change in $WWTP_{Gö}$ and holds at 68.9% in $WWTP_{Gw}$. The decomposition was run over phyla and again with genera nested within phylum, giving three terms, replacement among phyla, reshuffling among genera within a phylum, and change in place. A phylum resolving to a single genus, or absent at either end, has no nested split, so the three terms sum to slightly less than the observed change, 1.012 of 1.073 in $WWTP_{Gö}$ and 0.809 of 0.816 in $WWTP_{Gw}$, and are reported as percentages of their sum. The genus-resolution decomposition of the whole index uses its own unit set and returns a marginally different total, which is not used here.

No persistence filter was applied. For a lineage absent upstream the within-lineage contrast is undefined instead of merely unestimated, so no choice of strata recovers it, and the verdict of a persistence rule depends on the abundance floor chosen for it (Figure S4). Such a lineage contributes only to the between-lineage term by construction, so the between-lineage percentage measures the scale of turnover and bounds the within-lineage term, and does not apportion cause. Genus-level resolution, which bounds interpretation of the within-lineage term, is reported upstream and in the digester, by phylum and as a share of that term in Figure S6.

The three upstream stages were pooled into a single reference. Per-sample index values differ little among them, 2.39, 2.31 and 2.30 at S1, S2 and S3 in $WWTP_{Gö}$ and 2.59, 2.42 and 2.42 in $WWTP_{Gw}$, against 3.40 and 3.29 at S4, so the gradient along the train is small relative to the step into the digester. The decomposition was repeated with each upstream stage alone as the reference. The observed change ranged from 1.008 to 1.107 in $WWTP_{Gö}$ and from 0.709 to 0.876 in $WWTP_{Gw}$, while the between-lineage term held between 57.6 and 66.9% in $WWTP_{Gö}$ and between 69.5 and 70.3% in $WWTP_{Gw}$. Taking S3, the primary sludge fed to the digester, as the sole reference gives 60.9 and 70.3%. The upstream share of *Euryarchaeota* varies with the reference, from 0.017 to 0.300% in $WWTP_{Gö}$ and from 0.177 to 0.453% in $WWTP_{Gw}$, which moves the floor at which a persistence rule disqualifies it (Figure S4b) without changing the share of the positive between-lineage term it carries, 52.0 to 61.0% and 57.6 to 61.2%.

#### S1.4 Community composition

Count tables were assembled per taxonomic rank, giving 16 columns per plant (four stages by four samples). Alpha diversity was calculated at phylum level as the Shannon index and compared across stages with a Kruskal-Wallis test. Beta diversity was assessed by Bray-Curtis dissimilarity with principal coordinates analysis, PERMANOVA (adonis2, 999 permutations) and a multivariate dispersion test (betadisper with permutest, 999 permutations), all in vegan v2.7.2. Given only four samples per group, non-significant dispersion tests are reported as no detected difference and not as evidence of equal dispersion. Stage-wise differential abundance used ANCOM-BC2 v2.10.1 at species level, with S4 as the reference in a Dunnett-type design and a prevalence cut-off of 0.10, with structural-zero detection enabled and with the sensitivity-score filter for pseudo-count sensitivity, and species-level calls were post-filtered to proper binomials to remove unresolved placeholder names. Because these estimates are compositional, taxa are described as relatively depleted or relatively enriched. Genus-level estimates were computed on the same design and are not interpreted here.

##### S1.5 Pathogen reference list

The reference list holds 294 unique taxa, 293 bacterial and one fungal, *Candidozyma auris*, compiled from the NCBI Pathogen Detection organism list (https://www.ncbi.nlm.nih.gov/pathogens/species/) and the WHO Bacterial Priority Pathogens List 2024. One bacterial entry, *Shigella*, is resolved only to genus, and the fungal entry falls outside the bacterial count tables, so 292 bacterial binomials entered the comparison. Only taxa passing the ANCOM-BC2 prevalence filter were tested, and log-fold changes for matched pathogens were displayed as a stage-by-species heatmap.

##### S1.6 Resistome quantification

ARGs were identified with the Resistance Gene Identifier (RGI) v6.0.8 against CARD v4.0.1 on the predicted protein set of each coassembly. RGI was run at its default cut-offs, which return Perfect and Strict hits only, so no Loose or nudged hits enter the tables. Hits were joined to the ORF table to recover per-ORF TPM and raw read counts, and to the contig table to recover host lineage. ORFs sharing an Antibiotic Resistance Ontology accession within a sample were summed, giving gene-level matrices across 16 samples in parallel raw-count and TPM versions. Raw counts were used for count-based differential abundance and TPM for load and composition summaries. Differential abundance used DESeq2 v1.48.2 with design ~stage, S4 as the reference level and Benjamini-Hochberg correction at alpha = 0.05, with AROs detected in fewer than 2 of the 16 samples removed before fitting, so that a negative log2 fold change denotes higher abundance in S4. Fold changes were shrunk with ashr. The gene-level volcano applies a further threshold of an absolute shrunken log2 fold change of at least one and plots the negated value, so that positive values there indicate enrichment in the digester. Each ARG ORF was assigned a host genus from the taxonomy of the ORF, falling back to that of the parent contig, with genus labels matched to those of the KO table so that resistance and metabolic capacity refer to the same organisms, and host composition was summarized as TPM-weighted fractions per gene.

Three checks were applied to the vancomycin resistance genes before any interpretation of the S4 gene set, a census of operon components, co-location of core and accessory genes on the same contig, and alignment quality of the hits. Van classification matched fourteen AROs on the ARO name or the AMR gene family. Total resistome load per stage was then calculated as summed ARG TPM, both including and excluding the van accessory homologues identified by those checks. Genes were partitioned on significance across the three upstream contrasts, with no fold-change threshold, into a cleared fraction significantly higher upstream in at least one contrast and never higher in S4, a residual fraction significantly higher in S4 and never higher upstream, and two categories not used below, genes changing in both directions across contrasts and genes with no significant change. That partition is therefore wider than the set marked significant in the gene-level volcano, which also requires the fold-change threshold.

##### S1.7 Normalization to 16S rRNA gene copies

The equation of Li et al. (2015) divides each ARG count by the length of its CARD reference sequence and each 16S count by the length of the 16S sequence. The read-length term appears in both numerator and denominator and cancels, so it was omitted. 16S features were taken from the same per-stage orftables as the ARG counts (Molecule = rRNA, Gene name = 16S rRNA), using the raw mapped-read count and the per-feature Length NT. ARG reference lengths were parsed from the CARD 4.0.1 nucleotide FASTA files for all model types and joined on ARO accession, covering 310 of 310 AROs in $WWTP_{Gö}$ and 329 of 329 in $WWTP_{Gw}$. L16S was taken from these assemblies, since reads recruit only to the portion of each 16S gene that assembled, and no external database constant was used. The primary estimate summed per-feature normalized counts, which departs from the single mean length per stage of the published formulation. That form was run as a sensitivity estimate and gave total reductions of 1.45 and 1.17 fold against 1.23 and 0.99 fold for the primary, leaving the contrast with the non-van reductions of 3.83 and 2.88 fold unchanged. Vancomycin-related genes were flagged as in Section S1.6 and the ratio was computed with and without them. Stage differences were tested by Kruskal-Wallis with pairwise Wilcoxon rank-sum tests and Benjamini-Hochberg correction.

##### S1.8 Mobile genetic element context

ARG-carrying contigs were screened under identical settings in both plants. mobileOG-db (beatrix-1.6) was searched with DIAMOND v2.2.5 blastp at an expect value of 1e-10, query coverage of at least 80% and identity of at least 30%, keeping the single best hit per query. geNomad v1.12.0 was run end to end on the contigs under its default classification, and a contig counted as plasmid-borne if it appeared in the plasmid summary. IntegronFinder v2.0.6 was run with local maximum detection, recording complete integrons, clusters of attC sites lacking an integrase and integrase-only elements. ORF coordinates were parsed from the ORF identifier and checked against the contig length, and the distance from each ARG ORF to the nearest mobile element gene and to the nearest integron element was computed on the same contig, excluding the ARG ORF itself. A composite indicator, used for every test below, marked an ARG ORF as being in mobile context if its contig carried a plasmid assignment, or a mobile element gene lay within 5 kb, or an integron element lay within 5 kb. A 10 kb window was recorded alongside the 5 kb window and is not used in the tests below.

The comparison reported in Section 3.5 tests the host classification of Section 3.4 rather than the differentially abundant gene sets. Its unit is the individual ARG ORF that could be assigned to a named host genus also present in the functional tables, and the two groups are ARG ORFs in washout genera against ARG ORFs in genera that persisted or arrived, using the same fourfold rule on total orthologue-assigned counts as Section 3.4. The test is a two-sided Fisher exact test per plant, and agreement between the two plants rather than a single-plant p value was the criterion for a result. A secondary analysis addressed the imbalance in that comparison, since washout is close to the default class and the persisting and arriving group is small and dominated by rare genera. It restricted the comparison to genera holding at least 0.01% of upstream orthologue-assigned counts, divided those genera into quartiles of log upstream share, and estimated a Cochran-Mantel-Haenszel common odds ratio across the four strata. Matching on upstream share uses a quantity fixed before the transition, so it cannot respond to whether a genus later left. Floors of 0.001% and 0.1% were run alongside it. The inclusion floor, the stratification, the estimator, the sensitivity floors and the rule that a positive result required the same direction and p below 0.05 in both plants were written into the script headers before either analysis was run, and those headers are part of the deposited code.

Four limits apply to this comparison and none of them is removed by the design. The unit is the ORF, and ORFs are not independent, because they cluster within genes and within contigs, so the confidence intervals are narrower than the clustering warrants; the effect is to overstate the single significant plant and to understate the uncertainty on the null one, and the conclusion rests on disagreement in direction between plants rather than on either p value. The window criteria depend on contig geometry, since a neighbour cannot be found on a contig that does not extend 5 kb beyond the ARG ORF, and the full window is present for only a few percent of ARG ORFs, so the composite indicator is insensitive by construction and a real association could go undetected; this was quantified for the differentially abundant gene sets, where differential eligibility favoured the fraction scoring lower, and not for the host-genus comparison. Host assignment covers 40.9 and 40.1% of ARG ORFs and 38.0 and 33.7% of ARG abundance in the two plants, and the unassigned remainder sits on shorter contigs, which carries the same limitation stated in Section 3.4. Integrase-bearing class 1 integrons are near-absent in both plants, at 0.28% of ARG ORFs or below at every stage, so the integron component of the composite rests on attC clusters and integrase-only elements rather than on intact class 1 cassettes.

#### S1.9 Secondary host analyses

Host phylum composition was computed within the cleared and residual fractions only (Figure S8), since applying it to whole gene families would let promiscuous accessory genes dominate. Genera were classified on the change in their share of KO-assigned counts between the pooled upstream stages and S4, as washout where the S4 share fell below a quarter of the upstream share, arriver where it rose above four times the upstream share, and persister otherwise. This classification covers every ARG ORF carrying a named host genus, not only the differentially abundant sets. ARG abundance was summed per exchange class in TPM, and the share of ARG abundance assignable to a named genus is reported with it, since that share bounds every host-level result. The mobile-context comparison built on the same classification, with its unit, its estimator and its declared floors, is set out in Section S1.8 and is not repeated here.

#### S1.10 Controls and decision rules fixed before analysis

Loss of aerobic capacity was tested under three denominators, per KO-assigned count, per single-copy marker gene and per 16S rRNA gene copy. The marker set was the ribosomal protein orthologues of KEGG pathway ko03010 detected in all 16 samples of both plants, summarized per sample by the median count across markers, so that a few multi-copy or domain-skewed orthologues cannot drag the genome-equivalent estimate. The per 16S denominator is the most conservative of the three. Single-copy marker density itself rises at the digester, from 379 to 854 CPM in $WWTP_{Gö}$ and from 409 to 647 CPM in $WWTP_{Gw}$, which enlarges the divisor at S4 and so exaggerates losses measured per marker gene. Methanogenesis (M00567) was carried through as a positive control that must rise under every denominator, and a loss is claimed only where it holds per 16S copy.

The decision rule fixed in advance was that a positive result required the same direction, taken as the same side of no effect (an odds ratio above or below one, a log fold change above or below zero), and p below 0.05 in both plants, that agreement in direction with significance in one plant was suggestive, and that opposite directions were negative whatever the p values. Window sizes, analysis units, abundance floors, the stratified and standardized host comparisons of Sections S1.8 and S1.9 were all specified before the groups were compared, lineage-adjusted comparison being established practice for a compositional confounder.

**Table S1.** $WWTP_{Gö}$ samples and sequence read archive accessions.

| Stage | Description | Sample | Run accession |
| --- | --- | --- | --- |
| S1 | Hospital effluent | 1 | SRR11088470 |
| S1 | Hospital effluent | 2 | SRR11088430 |
| S1 | Hospital effluent | 3 | SRR11088412 |
| S1 | Hospital effluent | 4 | SRR11088393 |
| S2 | Works influent | 1 | SRR11088478 |
| S2 | Works influent | 2 | SRR11088438 |
| S2 | Works influent | 3 | SRR11088419 |
| S2 | Works influent | 4 | SRR11088401 |
| S3 | Primary sludge | 1 | SRR11088471 |
| S3 | Primary sludge | 2 | SRR11088431 |
| S3 | Primary sludge | 3 | SRR11088413 |
| S3 | Primary sludge | 4 | SRR11088394 |
| S4 | Anaerobic digester | 1 | SRR11088472 |
| S4 | Anaerobic digester | 2 | SRR11088432 |
| S4 | Anaerobic digester | 3 | SRR11088414 |
| S4 | Anaerobic digester | 4 | SRR11088395 |

**Table S2.** $WWTP_{Gw}$ samples and sequence read archive accessions.

| Stage | Description | Sample | Run accession |
| --- | --- | --- | --- |
| S1 | Hospital effluent | 1 | SRR11088387 |
| S1 | Hospital effluent | 2 | SRR11088421 |
| S1 | Hospital effluent | 3 | SRR11088403 |
| S1 | Hospital effluent | 4 | SRR11088480 |
| S2 | Works influent | 1 | SRR11088467 |
| S2 | Works influent | 2 | SRR11088427 |
| S2 | Works influent | 3 | SRR11088408 |
| S2 | Works influent | 4 | SRR11088390 |
| S3 | Primary sludge | 1 | SRR11088388 |
| S3 | Primary sludge | 2 | SRR11088423 |
| S3 | Primary sludge | 3 | SRR11088404 |
| S3 | Primary sludge | 4 | SRR11088481 |
| S4 | Anaerobic digester | 1 | SRR11088464 |
| S4 | Anaerobic digester | 2 | SRR11088424 |
| S4 | Anaerobic digester | 3 | SRR11088405 |
| S4 | Anaerobic digester | 4 | SRR11088482 |

**Table S3.** Terminal electron acceptor marker genes assigned to the four-tier redox ladder. (a) KEGG modules per tier, ordered from oxygen to carbon dioxide, with the number of constituent orthologues detected in each plant's assemblies. Modules were admitted on a single criterion, dissimilatory reduction of an inorganic terminal electron acceptor. Denitrification (M00529) and dissimilatory nitrate reduction to ammonium (M00530) share one rung, the nitrate reductases K00370, K00371, K00374, K02567 and K02568 belonging to both. Counts per module are not additive, since 31 of the 110 orthologues belong to more than one module.

| Tier | Terminal electron acceptor | KEGG module | Module name | KOs detected, $WWTP_{Gö}$ | KOs detected, $WWTP_{Gw}$ |
|---|---|---|---|---|---|
| 1 | $O_2$ | M00153 | Cytochrome bd ubiquinol oxidase | 2 | 2 |
| 1 | $O_2$ | M00154 | Cytochrome c oxidase | 12 | 6 |
| 1 | $O_2$ | M00155 | Cytochrome c oxidase, prokaryotes | 5 | 5 |
| 1 | $O_2$ | M00156 | Cytochrome c oxidase, $cbb_3$-type | 5 | 5 |
| 1 | $O_2$ | M00416 | Cytochrome $aa_3$-600 menaquinol oxidase | 1 | 1 |
| 1 | $O_2$ | M00417 | Cytochrome o ubiquinol oxidase | 4 | 4 |
| 2 | $NO_3^-$ | M00529 | Denitrification, nitrate => nitrogen | 10 | 10 |
| 2 | $NO_3^-$ | M00530 | Dissimilatory nitrate reduction, nitrate => ammonia | 9 | 9 |
| 3 | $SO_4^{2-}$ / $S^0$ | M00596 | Dissimilatory sulfate reduction, sulfate => $H_2S$ | 5 | 5 |
| 3 | $SO_4^{2-}$ / $S^0$ | M00986 | Sulfur reduction, sulfur => sulfide | 1 | 1 |
| 4 | $CO_2$ | M00356 | Methanogenesis, methanol => methane | 18 | 18 |
| 4 | $CO_2$ | M00357 | Methanogenesis, acetate => methane | 29 | 29 |
| 4 | $CO_2$ | M00377 | Reductive acetyl-CoA pathway (Wood-Ljungdahl pathway) | 11 | 11 |
| 4 | $CO_2$ | M00422 | Acetyl-CoA pathway, $CO_2$ => acetyl-CoA | 5 | 5 |
| 4 | $CO_2$ | M00563 | Methanogenesis, methylamine/dimethylamine/trimethylamine => methane | 19 | 20 |
| 4 | $CO_2$ | M00567 | Methanogenesis, $CO_2$ => methane | 35 | 36 |

**Table S3 continued.** (b) The orthologues themselves, listed under their module, with gene symbol, enzyme name and EC number where KEGG gives one. Membership was taken from the KEGG module-to-orthology link table and restricted to orthologues detected in that plant, Y marking detection. An orthologue in more than one module appears once per module. Module names are given in part (a) and are not repeated here; neither is the tier at which each orthologue was counted, every shared membership falling inside one tier, so the rule that counts an orthologue at the most reducing rung on which it occurs moves none between tiers.

| Tier | KEGG module | KO | Gene symbol | Enzyme | $WWTP_{Gö}$ | $WWTP_{Gw}$ |
|---|---|---|---|---|---|---|
| 1 | M00153 | K00425 | *cydA* | cytochrome bd ubiquinol oxidase subunit I [EC:7.1.1.7] | Y | Y |
| 1 | M00153 | K00426 | *cydB* | cytochrome bd ubiquinol oxidase subunit II [EC:7.1.1.7] | Y | Y |
| 1 | M00154 | K02256 | *COX1* | cytochrome c oxidase subunit 1 [EC:7.1.1.9] | Y | Y |
| 1 | M00154 | K02257 | *COX10, ctaB, cyoE* | heme o synthase [EC:2.5.1.141] | Y | Y |
| 1 | M00154 | K02258 | *COX11, ctaG* | cytochrome c oxidase assembly protein subunit 11 | Y | Y |
| 1 | M00154 | K02259 | *COX15, ctaA* | heme a synthase [EC:1.17.99.9] | Y | Y |
| 1 | M00154 | K02261 | *COX2* | cytochrome c oxidase subunit 2 | Y | Y |
| 1 | M00154 | K02262 | *COX3* | cytochrome c oxidase subunit 3 | Y | Y |
| 1 | M00154 | K02263 | *COX4* | cytochrome c oxidase subunit 4 | Y | - |
| 1 | M00154 | K02264 | *COX5A* | cytochrome c oxidase subunit 5a | Y | - |
| 1 | M00154 | K02265 | *COX5B* | cytochrome c oxidase subunit 5b | Y | - |
| 1 | M00154 | K02266 | *COX6A* | cytochrome c oxidase subunit 6a | Y | - |
| 1 | M00154 | K02267 | *COX6B* | cytochrome c oxidase subunit 6b | Y | - |
| 1 | M00154 | K02272 | *COX7C* | cytochrome c oxidase subunit 7c | Y | - |
| 1 | M00155 | K02274 | *coxA, ctaD* | cytochrome c oxidase subunit I [EC:7.1.1.9] | Y | Y |
| 1 | M00155 | K02275 | *coxB, ctaC* | cytochrome c oxidase subunit II [EC:7.1.1.9] | Y | Y |
| 1 | M00155 | K02276 | *coxC, ctaE* | cytochrome c oxidase subunit III [EC:7.1.1.9] | Y | Y |
| 1 | M00155 | K02277 | *coxD, ctaF* | cytochrome c oxidase subunit IV [EC:7.1.1.9] | Y | Y |
| 1 | M00155 | K15408 | *coxAC* | cytochrome c oxidase subunit I+III [EC:7.1.1.9] | Y | Y |
| 1 | M00156 | K00404 | *ccoN* | cytochrome c oxidase cbb3-type subunit I [EC:7.1.1.9] | Y | Y |
| 1 | M00156 | K00405 | *ccoO* | cytochrome c oxidase cbb3-type subunit II | Y | Y |
| 1 | M00156 | K00406 | *ccoP* | cytochrome c oxidase cbb3-type subunit III | Y | Y |
| 1 | M00156 | K00407 | *ccoQ* | cytochrome c oxidase cbb3-type subunit IV | Y | Y |
| 1 | M00156 | K15862 | *ccoNO* | cytochrome c oxidase cbb3-type subunit I/II [EC:7.1.1.9] | Y | Y |
| 1 | M00416 | K02827 | *qoxB* | cytochrome aa3-600 menaquinol oxidase subunit I [EC:7.1.1.5] | Y | Y |
| 1 | M00417 | K02297 | *cyoA* | cytochrome o ubiquinol oxidase subunit II [EC:7.1.1.3] | Y | Y |
| 1 | M00417 | K02298 | *cyoB* | cytochrome o ubiquinol oxidase subunit I [EC:7.1.1.3] | Y | Y |
| 1 | M00417 | K02299 | *cyoC* | cytochrome o ubiquinol oxidase subunit III | Y | Y |
| 1 | M00417 | K02300 | *cyoD* | cytochrome o ubiquinol oxidase subunit IV | Y | Y |
| 2 | M00529 | K00368 | *nirK* | nitrite reductase (NO-forming) [EC:1.7.2.1] | Y | Y |
| 2 | M00529 | K00370 | *narG, narZ, nxrA* | nitrate reductase / nitrite oxidoreductase, alpha subunit [EC:1.7.5.1 1.7.99.-] | Y | Y |
| 2 | M00529 | K00371 | *narH, narY, nxrB* | nitrate reductase / nitrite oxidoreductase, beta subunit [EC:1.7.5.1 1.7.99.-] | Y | Y |
| 2 | M00529 | K00374 | *narI, narV* | nitrate reductase gamma subunit [EC:1.7.5.1 1.7.99.-] | Y | Y |

| Tier | KEGG module | KO | Gene symbol | Enzyme | $WWTP_{Gö}$ | $WWTP_{Gw}$ |
|---|---|---|---|---|---|---|
| 2 | M00529 | K00376 | *nosZ* | nitrous-oxide reductase [EC:1.7.2.4] | Y | Y |
| 2 | M00529 | K02305 | *norC* | nitric oxide reductase subunit C | Y | Y |
| 2 | M00529 | K02567 | *napA* | nitrate reductase (cytochrome) [EC:1.9.6.1] | Y | Y |
| 2 | M00529 | K02568 | *napB* | nitrate reductase (cytochrome), electron transfer subunit | Y | Y |
| 2 | M00529 | K04561 | *norB* | nitric oxide reductase subunit B [EC:1.7.2.5] | Y | Y |
| 2 | M00529 | K15864 | *nirS* | nitrite reductase (NO-forming) / hydroxylamine reductase [EC:1.7.2.1 1.7.99.1] | Y | Y |
| 2 | M00530 | K00362 | *nirB* | nitrite reductase (NADH) large subunit [EC:1.7.1.15] | Y | Y |
| 2 | M00530 | K00363 | *nirD* | nitrite reductase (NADH) small subunit [EC:1.7.1.15] | Y | Y |
| 2 | M00530 | K00370 | *narG, narZ, nxrA* | nitrate reductase / nitrite oxidoreductase, alpha subunit [EC:1.7.5.1 1.7.99.-] | Y | Y |
| 2 | M00530 | K00371 | *narH, narY, nxrB* | nitrate reductase / nitrite oxidoreductase, beta subunit [EC:1.7.5.1 1.7.99.-] | Y | Y |
| 2 | M00530 | K00374 | *narI, narV* | nitrate reductase gamma subunit [EC:1.7.5.1 1.7.99.-] | Y | Y |
| 2 | M00530 | K02567 | *napA* | nitrate reductase (cytochrome) [EC:1.9.6.1] | Y | Y |
| 2 | M00530 | K02568 | *napB* | nitrate reductase (cytochrome), electron transfer subunit | Y | Y |
| 2 | M00530 | K03385 | *nrfA* | nitrite reductase (cytochrome c-552) [EC:1.7.2.2] | Y | Y |
| 2 | M00530 | K15876 | *nrfH* | cytochrome c nitrite reductase small subunit | Y | Y |
| 3 | M00596 | K00394 | *aprA* | adenylylsulfate reductase, subunit A [EC:1.8.99.2] | Y | Y |
| 3 | M00596 | K00395 | *aprB* | adenylylsulfate reductase, subunit B [EC:1.8.99.2] | Y | Y |
| 3 | M00596 | K00958 | *sat, met3* | sulfate adenylyltransferase [EC:2.7.7.4] | Y | Y |
| 3 | M00596 | K11180 | *dsrA* | dissimilatory sulfite reductase alpha subunit [EC:1.8.99.5] | Y | Y |
| 3 | M00596 | K11181 | *dsrB* | dissimilatory sulfite reductase beta subunit [EC:1.8.99.5] | Y | Y |
| 3 | M00986 | K18367 | *CoADR* | CoA-dependent NAD(P)H sulfur oxidoreductase [EC:1.8.1.18] | Y | Y |
| 4 | M00356 | K00125 | *fdhB* | formate dehydrogenase (coenzyme F420) beta subunit [EC:1.17.98.3 1.8.98.6] | Y | Y |
| 4 | M00356 | K00399 | *mcrA* | methyl-coenzyme M reductase alpha subunit [EC:2.8.4.1] | Y | Y |
| 4 | M00356 | K00401 | *mcrB* | methyl-coenzyme M reductase beta subunit [EC:2.8.4.1] | Y | Y |
| 4 | M00356 | K00402 | *mcrG* | methyl-coenzyme M reductase gamma subunit [EC:2.8.4.1] | Y | Y |
| 4 | M00356 | K03388 | *hdrA2* | heterodisulfide reductase subunit A2 [EC:1.8.7.3 1.8.98.4 1.8.98.5 1.8.98.6] | Y | Y |
| 4 | M00356 | K03389 | *hdrB2* | heterodisulfide reductase subunit B2 [EC:1.8.7.3 1.8.98.4 1.8.98.5 1.8.98.6] | Y | Y |
| 4 | M00356 | K03390 | *hdrC2* | heterodisulfide reductase subunit C2 [EC:1.8.7.3 1.8.98.4 1.8.98.5 1.8.98.6] | Y | Y |
| 4 | M00356 | K04480 | *mtaB* | methanol---5-hydroxybenzimidazolylcobamide Co-methyltransferase [EC:2.1.1.90] | Y | Y |
| 4 | M00356 | K08264 | *hdrD* | heterodisulfide reductase subunit D [EC:1.8.98.1] | Y | Y |
| 4 | M00356 | K08265 | *hdrE* | heterodisulfide reductase subunit E [EC:1.8.98.1] | Y | Y |
| 4 | M00356 | K14080 | *mtaA* | [methyl-Co(III) methanol/glycine betaine-specific corrinoid protein]:coenzyme M methyltransferase [EC:2.1.1.246 2.1.1.377] | Y | Y |
| 4 | M00356 | K14081 | *mtaC* | methanol corrinoid protein | Y | Y |

| **Tier** | **KEGG module** | **KO** | **Gene symbol** | **Enzyme** | **$WWTP_{Gö}$** | **$WWTP_{Gw}$** |
|---|---|---|---|---|---|---|
| 4 | M00356 | K14126 | *mvhA, vhuA, vhcA* | F420-non-reducing hydrogenase large subunit [EC:1.12.99.- 1.8.98.5] | Y | Y |
| 4 | M00356 | K14127 | *mvhD, vhuD, vhcD* | F420-non-reducing hydrogenase iron-sulfur subunit [EC:1.12.99.- 1.8.98.5 1.8.98.6] | Y | Y |
| 4 | M00356 | K14128 | *mvhG, vhuG, vhcG* | F420-non-reducing hydrogenase small subunit [EC:1.12.99.- 1.8.98.5] | Y | Y |
| 4 | M00356 | K22480 | *hdrA1* | heterodisulfide reductase subunit A1 [EC:1.8.7.3] | Y | Y |
| 4 | M00356 | K22481 | *hdrB1* | heterodisulfide reductase subunit B1 [EC:1.8.7.3] | Y | Y |
| 4 | M00356 | K22482 | *hdrC1* | heterodisulfide reductase subunit C1 [EC:1.8.7.3] | Y | Y |
| 4 | M00357 | K00125 | *fdhB* | formate dehydrogenase (coenzyme F420) beta subunit [EC:1.17.98.3 1.8.98.6] | Y | Y |
| 4 | M00357 | K00193 | *cdhC* | acetyl-CoA decarbonylase/synthase, CODH/ACS complex subunit beta [EC:2.3.1.169] | Y | Y |
| 4 | M00357 | K00194 | *cdhD, acsD* | acetyl-CoA decarbonylase/synthase, CODH/ACS complex subunit delta [EC:2.1.1.245] | Y | Y |
| 4 | M00357 | K00197 | *cdhE, acsC* | acetyl-CoA decarbonylase/synthase, CODH/ACS complex subunit gamma [EC:2.1.1.245] | Y | Y |
| 4 | M00357 | K00399 | *mcrA* | methyl-coenzyme M reductase alpha subunit [EC:2.8.4.1] | Y | Y |
| 4 | M00357 | K00401 | *mcrB* | methyl-coenzyme M reductase beta subunit [EC:2.8.4.1] | Y | Y |
| 4 | M00357 | K00402 | *mcrG* | methyl-coenzyme M reductase gamma subunit [EC:2.8.4.1] | Y | Y |
| 4 | M00357 | K00577 | *mtrA* | tetrahydromethanopterin S-methyltransferase subunit A [EC:2.1.1.86] | Y | Y |
| 4 | M00357 | K00578 | *mtrB* | tetrahydromethanopterin S-methyltransferase subunit B [EC:2.1.1.86] | Y | Y |
| 4 | M00357 | K00579 | *mtrC* | tetrahydromethanopterin S-methyltransferase subunit C [EC:2.1.1.86] | Y | Y |
| 4 | M00357 | K00580 | *mtrD* | tetrahydromethanopterin S-methyltransferase subunit D [EC:2.1.1.86] | Y | Y |
| 4 | M00357 | K00581 | *mtrE* | tetrahydromethanopterin S-methyltransferase subunit E [EC:2.1.1.86] | Y | Y |
| 4 | M00357 | K00582 | *mtrF* | tetrahydromethanopterin S-methyltransferase subunit F [EC:2.1.1.86] | Y | Y |
| 4 | M00357 | K00583 | *mtrG* | tetrahydromethanopterin S-methyltransferase subunit G [EC:2.1.1.86] | Y | Y |
| 4 | M00357 | K00584 | *mtrH* | tetrahydromethanopterin S-methyltransferase subunit H [EC:2.1.1.86] | Y | Y |
| 4 | M00357 | K00625 | *pta* | phosphate acetyltransferase [EC:2.3.1.8] | Y | Y |
| 4 | M00357 | K00925 | *ackA* | acetate kinase [EC:2.7.2.1] | Y | Y |
| 4 | M00357 | K01895 | *ACSS1_2, acs* | acetyl-CoA synthetase [EC:6.2.1.1] | Y | Y |
| 4 | M00357 | K03388 | *hdrA2* | heterodisulfide reductase subunit A2 [EC:1.8.7.3 1.8.98.4 1.8.98.5 1.8.98.6] | Y | Y |
| 4 | M00357 | K03389 | *hdrB2* | heterodisulfide reductase subunit B2 [EC:1.8.7.3 1.8.98.4 1.8.98.5 1.8.98.6] | Y | Y |
| 4 | M00357 | K03390 | *hdrC2* | heterodisulfide reductase subunit C2 [EC:1.8.7.3 1.8.98.4 1.8.98.5 1.8.98.6] | Y | Y |
| 4 | M00357 | K08264 | *hdrD* | heterodisulfide reductase subunit D [EC:1.8.98.1] | Y | Y |
| 4 | M00357 | K08265 | *hdrE* | heterodisulfide reductase subunit E [EC:1.8.98.1] | Y | Y |
| 4 | M00357 | K14126 | *mvhA, vhuA, vhcA* | F420-non-reducing hydrogenase large subunit [EC:1.12.99.- 1.8.98.5] | Y | Y |

| Tier | KEGG module | KO | Gene symbol | Enzyme | $WWTP_{Gö}$ | $WWTP_{Gw}$ |
|---|---|---|---|---|---|---|
| 4 | M00357 | K14127 | *mvhD, vhuD, vhcD* | F420-non-reducing hydrogenase iron-sulfur subunit [EC:1.12.99.- 1.8.98.5 1.8.98.6] | Y | Y |
| 4 | M00357 | K14128 | *mvhG, vhuG, vhcG* | F420-non-reducing hydrogenase small subunit [EC:1.12.99.- 1.8.98.5] | Y | Y |
| 4 | M00357 | K22480 | *hdrA1* | heterodisulfide reductase subunit A1 [EC:1.8.7.3] | Y | Y |
| 4 | M00357 | K22481 | *hdrB1* | heterodisulfide reductase subunit B1 [EC:1.8.7.3] | Y | Y |
| 4 | M00357 | K22482 | *hdrC1* | heterodisulfide reductase subunit C1 [EC:1.8.7.3] | Y | Y |
| 4 | M00377 | K00194 | *cdhD, acsD* | acetyl-CoA decarbonylase/synthase, CODH/ACS complex subunit delta [EC:2.1.1.245] | Y | Y |
| 4 | M00377 | K00197 | *cdhE, acsC* | acetyl-CoA decarbonylase/synthase, CODH/ACS complex subunit gamma [EC:2.1.1.245] | Y | Y |
| 4 | M00377 | K00198 | *cooS, acsA* | anaerobic carbon-monoxide dehydrogenase catalytic subunit [EC:1.2.7.4] | Y | Y |
| 4 | M00377 | K00297 | *metF, MTHFR* | methylenetetrahydrofolate reductase (NADH) [EC:1.5.1.54] | Y | Y |
| 4 | M00377 | K01491 | *folD* | methylenetetrahydrofolate dehydrogenase (NADP+) / methenyltetrahydrofolate cyclohydrolase [EC:1.5.1.5 3.5.4.9] | Y | Y |
| 4 | M00377 | K01938 | *fhs* | formate--tetrahydrofolate ligase [EC:6.3.4.3] | Y | Y |
| 4 | M00377 | K05299 | *fdhA* | formate dehydrogenase (NADP+) alpha subunit [EC:1.17.1.10] | Y | Y |
| 4 | M00377 | K14138 | *acsB* | acetyl-CoA synthase [EC:2.3.1.169] | Y | Y |
| 4 | M00377 | K15022 | *fdhB* | formate dehydrogenase (NADP+) beta subunit [EC:1.17.1.10] | Y | Y |
| 4 | M00377 | K15023 | *acsE* | 5-methyltetrahydrofolate corrinoid/iron sulfur protein methyltransferase [EC:2.1.1.258] | Y | Y |
| 4 | M00377 | K22015 | *fdhF* | formate dehydrogenase (hydrogenase) [EC:1.17.98.4 1.17.98.-] | Y | Y |
| 4 | M00422 | K00192 | *cdhA* | anaerobic carbon-monoxide dehydrogenase, CODH/ACS complex subunit alpha [EC:1.2.7.4] | Y | Y |
| 4 | M00422 | K00193 | *cdhC* | acetyl-CoA decarbonylase/synthase, CODH/ACS complex subunit beta [EC:2.3.1.169] | Y | Y |
| 4 | M00422 | K00194 | *cdhD, acsD* | acetyl-CoA decarbonylase/synthase, CODH/ACS complex subunit delta [EC:2.1.1.245] | Y | Y |
| 4 | M00422 | K00195 | *cdhB* | anaerobic carbon-monoxide dehydrogenase, CODH/ACS complex subunit epsilon | Y | Y |
| 4 | M00422 | K00197 | *cdhE, acsC* | acetyl-CoA decarbonylase/synthase, CODH/ACS complex subunit gamma [EC:2.1.1.245] | Y | Y |
| 4 | M00563 | K00125 | *fdhB* | formate dehydrogenase (coenzyme F420) beta subunit [EC:1.17.98.3 1.8.98.6] | Y | Y |
| 4 | M00563 | K00399 | *mcrA* | methyl-coenzyme M reductase alpha subunit [EC:2.8.4.1] | Y | Y |
| 4 | M00563 | K00401 | *mcrB* | methyl-coenzyme M reductase beta subunit [EC:2.8.4.1] | Y | Y |
| 4 | M00563 | K00402 | *mcrG* | methyl-coenzyme M reductase gamma subunit [EC:2.8.4.1] | Y | Y |
| 4 | M00563 | K03388 | *hdrA2* | heterodisulfide reductase subunit A2 [EC:1.8.7.3 1.8.98.4 1.8.98.5 1.8.98.6] | Y | Y |
| 4 | M00563 | K03389 | *hdrB2* | heterodisulfide reductase subunit B2 [EC:1.8.7.3 1.8.98.4 1.8.98.5 1.8.98.6] | Y | Y |
| 4 | M00563 | K03390 | *hdrC2* | heterodisulfide reductase subunit C2 [EC:1.8.7.3 1.8.98.4 1.8.98.5 1.8.98.6] | Y | Y |
| 4 | M00563 | K08264 | *hdrD* | heterodisulfide reductase subunit D [EC:1.8.98.1] | Y | Y |

| Tier | KEGG module | KO | Gene symbol | Enzyme | $WWTP_{Gö}$ | $WWTP_{Gw}$ |
|---|---|---|---|---|---|---|
| 4 | M00563 | K08265 | *hdrE* | heterodisulfide reductase subunit E [EC:1.8.98.1] | Y | Y |
| 4 | M00563 | K14083 | *mttB* | trimethylamine---corrinoid protein Co-methyltransferase [EC:2.1.1.250] | Y | Y |
| 4 | M00563 | K14084 | *mttC* | trimethylamine corrinoid protein | Y | Y |
| 4 | M00563 | K14126 | *mvhA, vhuA, vhcA* | F420-non-reducing hydrogenase large subunit [EC:1.12.99.- 1.8.98.5] | Y | Y |
| 4 | M00563 | K14127 | *mvhD, vhuD, vhcD* | F420-non-reducing hydrogenase iron-sulfur subunit [EC:1.12.99.- 1.8.98.5 1.8.98.6] | Y | Y |
| 4 | M00563 | K14128 | *mvhG, vhuG, vhcG* | F420-non-reducing hydrogenase small subunit [EC:1.12.99.- 1.8.98.5] | Y | Y |
| 4 | M00563 | K16176 | *mtmB* | methylamine---corrinoid protein Co-methyltransferase [EC:2.1.1.248] | Y | Y |
| 4 | M00563 | K16178 | *mtbB* | dimethylamine---corrinoid protein Co-methyltransferase [EC:2.1.1.249] | - | Y |
| 4 | M00563 | K16179 | *mtbC* | dimethylamine corrinoid protein | Y | Y |
| 4 | M00563 | K22480 | *hdrA1* | heterodisulfide reductase subunit A1 [EC:1.8.7.3] | Y | Y |
| 4 | M00563 | K22481 | *hdrB1* | heterodisulfide reductase subunit B1 [EC:1.8.7.3] | Y | Y |
| 4 | M00563 | K22482 | *hdrC1* | heterodisulfide reductase subunit C1 [EC:1.8.7.3] | Y | Y |
| 4 | M00567 | K00125 | *fdhB* | formate dehydrogenase (coenzyme F420) beta subunit [EC:1.17.98.3 1.8.98.6] | Y | Y |
| 4 | M00567 | K00200 | *fwdA, fmdA* | formylmethanofuran dehydrogenase subunit A [EC:1.2.7.12] | Y | Y |
| 4 | M00567 | K00201 | *fwdB, fmdB* | formylmethanofuran dehydrogenase subunit B [EC:1.2.7.12] | Y | Y |
| 4 | M00567 | K00202 | *fwdC, fmdC* | formylmethanofuran dehydrogenase subunit C [EC:1.2.7.12] | Y | Y |
| 4 | M00567 | K00203 | *fwdD, fmdD* | formylmethanofuran dehydrogenase subunit D [EC:1.2.7.12] | Y | Y |
| 4 | M00567 | K00204 | *fwdH* | 4Fe-4S ferredoxin | - | Y |
| 4 | M00567 | K00205 | *fwdF, fmdF* | 4Fe-4S ferredoxin | Y | Y |
| 4 | M00567 | K00319 | *mtd* | methylenetetrahydromethanopterin dehydrogenase [EC:1.5.98.1] | Y | Y |
| 4 | M00567 | K00320 | *mer* | 5,10-methylenetetrahydromethanopterin reductase [EC:1.5.98.2] | Y | Y |
| 4 | M00567 | K00399 | *mcrA* | methyl-coenzyme M reductase alpha subunit [EC:2.8.4.1] | Y | Y |
| 4 | M00567 | K00401 | *mcrB* | methyl-coenzyme M reductase beta subunit [EC:2.8.4.1] | Y | Y |
| 4 | M00567 | K00402 | *mcrG* | methyl-coenzyme M reductase gamma subunit [EC:2.8.4.1] | Y | Y |
| 4 | M00567 | K00577 | *mtrA* | tetrahydromethanopterin S-methyltransferase subunit A [EC:2.1.1.86] | Y | Y |
| 4 | M00567 | K00578 | *mtrB* | tetrahydromethanopterin S-methyltransferase subunit B [EC:2.1.1.86] | Y | Y |
| 4 | M00567 | K00579 | *mtrC* | tetrahydromethanopterin S-methyltransferase subunit C [EC:2.1.1.86] | Y | Y |
| 4 | M00567 | K00580 | *mtrD* | tetrahydromethanopterin S-methyltransferase subunit D [EC:2.1.1.86] | Y | Y |
| 4 | M00567 | K00581 | *mtrE* | tetrahydromethanopterin S-methyltransferase subunit E [EC:2.1.1.86] | Y | Y |
| 4 | M00567 | K00582 | *mtrF* | tetrahydromethanopterin S-methyltransferase subunit F [EC:2.1.1.86] | Y | Y |

| Tier | KEGG module | KO | Gene symbol | Enzyme | $WWTP_{Gö}$ | $WWTP_{Gw}$ |
|---|---|---|---|---|---|---|
| 4 | M00567 | K00583 | *mtrG* | tetrahydromethanopterin S-methyltransferase subunit G [EC:2.1.1.86] | Y | Y |
| 4 | M00567 | K00584 | *mtrH* | tetrahydromethanopterin S-methyltransferase subunit H [EC:2.1.1.86] | Y | Y |
| 4 | M00567 | K00672 | *ftr* | formylmethanofuran--tetrahydromethanopterin N-formyltransferase [EC:2.3.1.101] | Y | Y |
| 4 | M00567 | K01499 | *mch* | methenyltetrahydromethanopterin cyclohydrolase [EC:3.5.4.27] | Y | Y |
| 4 | M00567 | K03388 | *hdrA2* | heterodisulfide reductase subunit A2 [EC:1.8.7.3 1.8.98.4 1.8.98.5 1.8.98.6] | Y | Y |
| 4 | M00567 | K03389 | *hdrB2* | heterodisulfide reductase subunit B2 [EC:1.8.7.3 1.8.98.4 1.8.98.5 1.8.98.6] | Y | Y |
| 4 | M00567 | K03390 | *hdrC2* | heterodisulfide reductase subunit C2 [EC:1.8.7.3 1.8.98.4 1.8.98.5 1.8.98.6] | Y | Y |
| 4 | M00567 | K08264 | *hdrD* | heterodisulfide reductase subunit D [EC:1.8.98.1] | Y | Y |
| 4 | M00567 | K08265 | *hdrE* | heterodisulfide reductase subunit E [EC:1.8.98.1] | Y | Y |
| 4 | M00567 | K11260 | *fwdG* | 4Fe-4S ferredoxin | Y | Y |
| 4 | M00567 | K11261 | *fwdE, fmdE* | formylmethanofuran dehydrogenase subunit E [EC:1.2.7.12] | Y | Y |
| 4 | M00567 | K13942 | *hmd* | 5,10-methenyltetrahydromethanopterin hydrogenase [EC:1.12.98.2] | Y | Y |
| 4 | M00567 | K14126 | *mvhA, vhuA, vhcA* | F420-non-reducing hydrogenase large subunit [EC:1.12.99.- 1.8.98.5] | Y | Y |
| 4 | M00567 | K14127 | *mvhD, vhuD, vhcD* | F420-non-reducing hydrogenase iron-sulfur subunit [EC:1.12.99.- 1.8.98.5 1.8.98.6] | Y | Y |
| 4 | M00567 | K14128 | *mvhG, vhuG, vhcG* | F420-non-reducing hydrogenase small subunit [EC:1.12.99.- 1.8.98.5] | Y | Y |
| 4 | M00567 | K22480 | *hdrA1* | heterodisulfide reductase subunit A1 [EC:1.8.7.3] | Y | Y |
| 4 | M00567 | K22481 | *hdrB1* | heterodisulfide reductase subunit B1 [EC:1.8.7.3] | Y | Y |
| 4 | M00567 | K22482 | *hdrC1* | heterodisulfide reductase subunit C1 [EC:1.8.7.3] | Y | Y |

**Table S4.** ARG abundance normalized to 16S rRNA gene copies, by treatment stage. Values are per 16S rRNA gene copy, with and without van accessory homologues.

| Plant | Stage | 16S features (n) | 16S mean length (bp) | 16S reads | Total ARG/16S | Non-van ARG/16S | van ARG/16S |
|---|---|---|---|---|---|---|---|
| $WWTP_{Gö}$ | S1 | 5309 | 316.8 | 86,263 | 0.329 +/- 0.089 | 0.285 +/- 0.100 | 0.044 +/- 0.018 |
| $WWTP_{Gö}$ | S2 | 3992 | 351.8 | 85,074 | 0.164 +/- 0.054 | 0.137 +/- 0.044 | 0.027 +/- 0.011 |
| $WWTP_{Gö}$ | S3 | 4192 | 336.8 | 58,642 | 0.150 +/- 0.029 | 0.128 +/- 0.024 | 0.022 +/- 0.009 |
| $WWTP_{Gö}$ | S4 | 2950 | 415.8 | 30,738 | 0.267 +/- 0.024 | 0.074 +/- 0.011 | 0.193 +/- 0.017 |
| $WWTP_{Gw}$ | S1 | 6860 | 311.0 | 93,363 | 0.286 +/- 0.052 | 0.233 +/- 0.067 | 0.053 +/- 0.019 |
| $WWTP_{Gw}$ | S2 | 6537 | 328.8 | 87,070 | 0.138 +/- 0.018 | 0.114 +/- 0.021 | 0.024 +/- 0.006 |
| $WWTP_{Gw}$ | S3 | 6064 | 339.7 | 83,138 | 0.141 +/- 0.023 | 0.116 +/- 0.025 | 0.025 +/- 0.005 |
| $WWTP_{Gw}$ | S4 | 2978 | 413.1 | 49,700 | 0.287 +/- 0.029 | 0.081 +/- 0.007 | 0.207 +/- 0.023 |

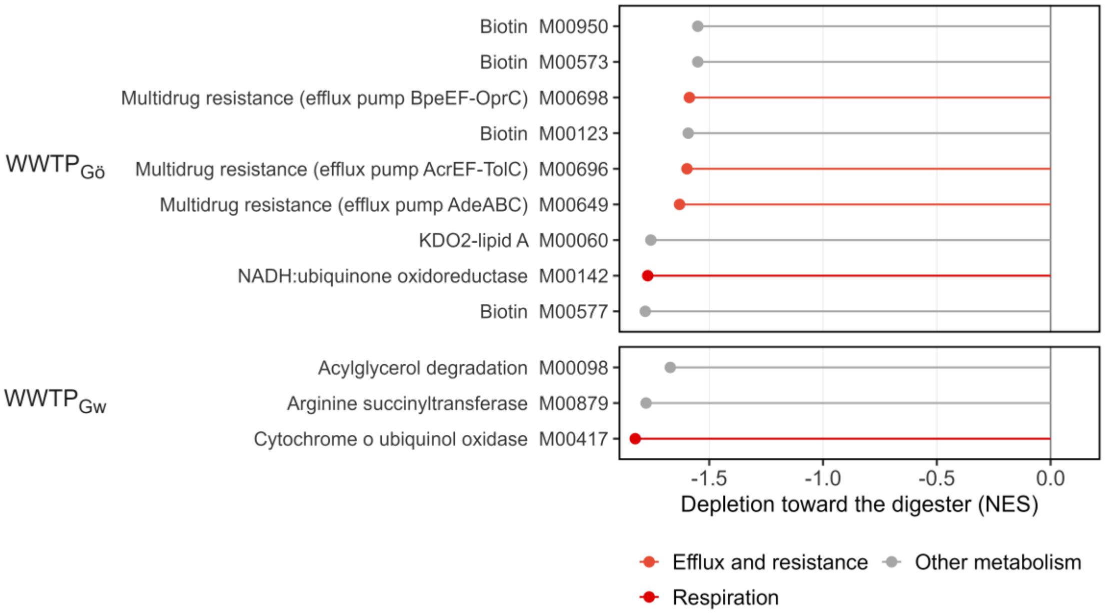


**Figure S1.** KEGG modules significantly depleted toward the digester in each plant. Normalized enrichment scores from the S1 against S4 contrast for every module reaching Benjamini-Hochberg adjusted p below 0.05 with a negative score, colored by functional class. The two plants share no depleted module, which is why the module-level result is reported as agreement on the gain alone and the targeted per 16S rRNA gene copy comparison of individual oxidases carries the evidence of loss.

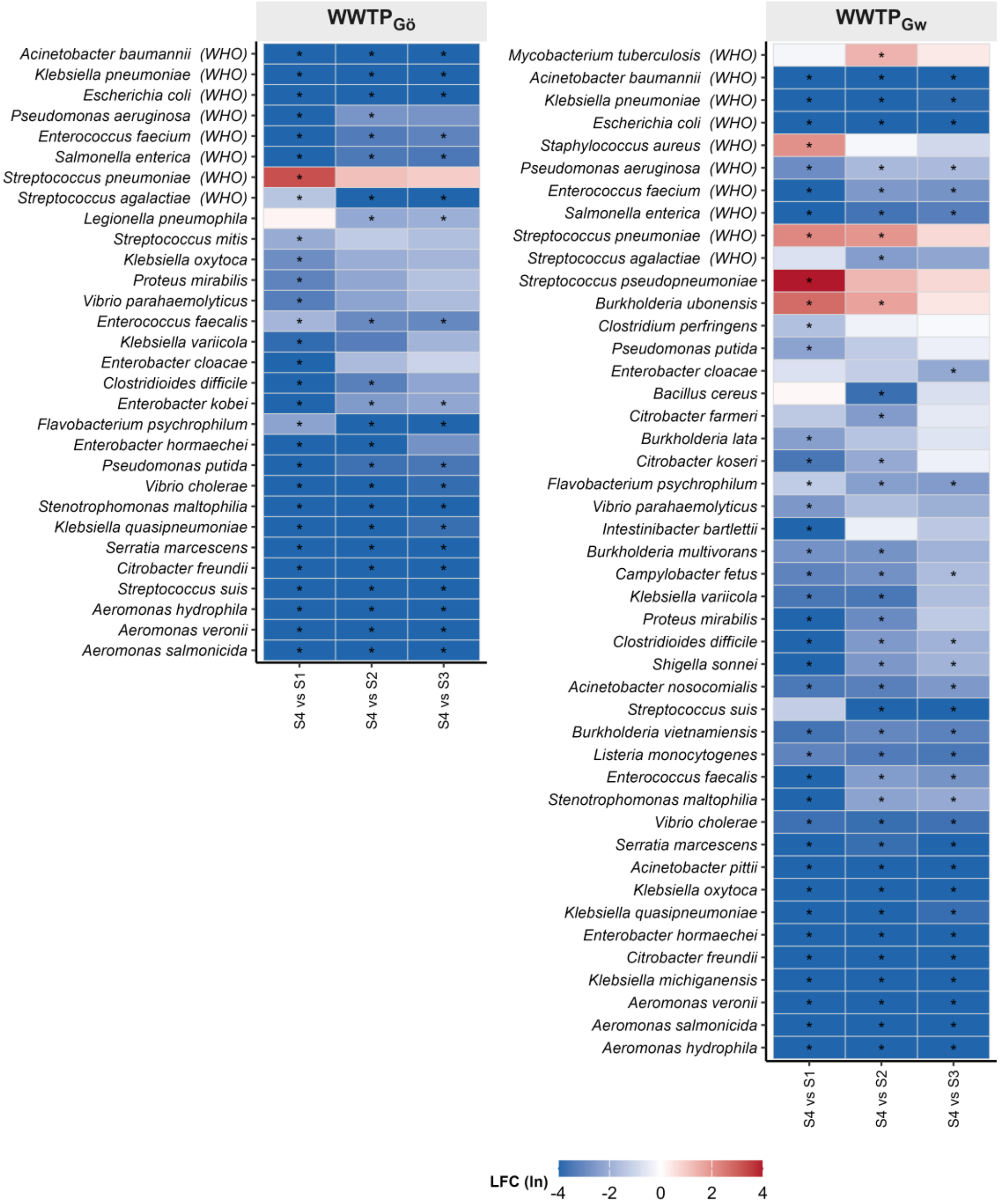


**Figure S2.** Differential abundance of clinical pathogens between the anaerobic digester and each upstream stage. Cells give ANCOM-BC2 log-fold changes on the natural-log scale from a Dunnett-type comparison against S4, so positive values indicate higher abundance upstream. Species were tested independently in each plant and only those passing the sensitivity-score filter are shown, 30 in $WWTP_{Gö}$ and 45 in $WWTP_{Gw}$.

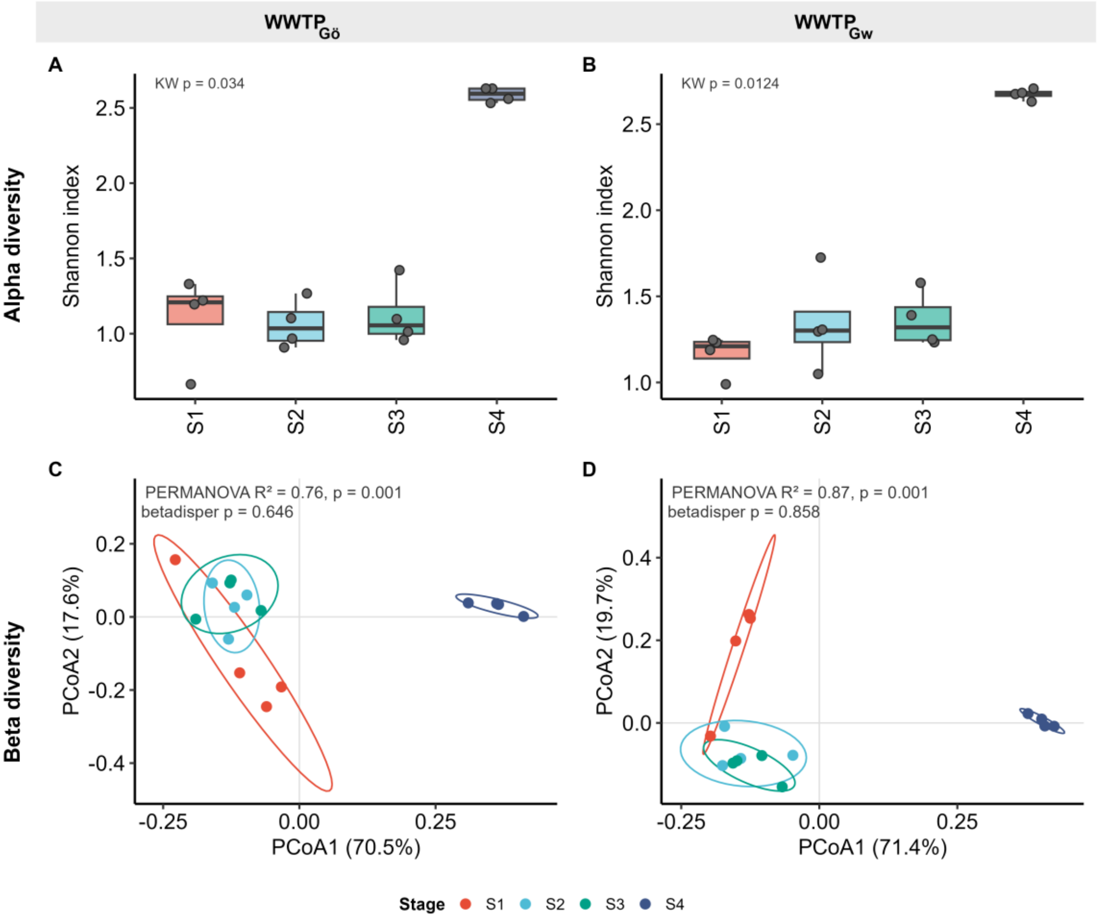


**Figure S3.** Alpha and beta diversity of the phylum-level community by treatment stage. (a, b) Shannon diversity on raw phylum counts for $WWTP_{Gö}$ and $WWTP_{Gw}$, with p from a Kruskal-Wallis test across stages ($n = 4$ per stage). (c, d) Principal coordinates analysis of Bray-Curtis dissimilarity on relative abundances for the same plants, with the variance explained given on each axis. Points are individual samples colored by stage. Stage explained 76.1% of the compositional variance in $WWTP_{Gö}$ (adonis2 $F = 12.75$, $p = 0.001$) and 86.9% in $WWTP_{Gw}$ ($F = 26.52$, $p = 0.001$), over 999 permutations with seed 42. Multivariate dispersion did not differ detectably between stages.

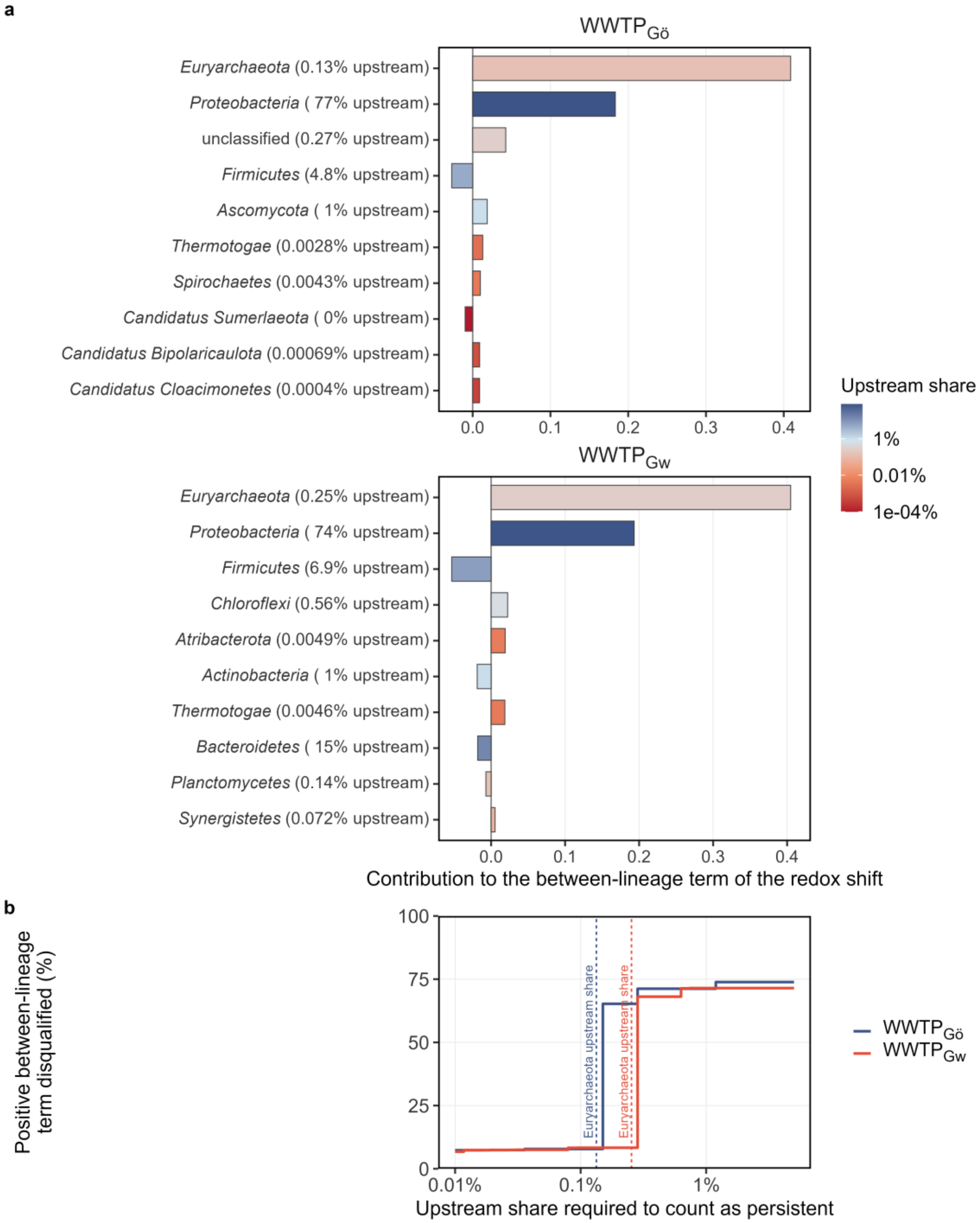



**Figure S4.** What a persistent-phylum control disqualifies. (a) Per-phylum contributions to the between-lineage term of the redox shift, for the ten phyla with the largest absolute contribution in each plant, with each phylum's upstream share given in its label and fill giving that share on a log scale. (b) Share of the positive between-lineage term that a persistence rule would disqualify, as a function of the upstream share required to count as persistent, with *Euryarchaeota*'s upstream share marked in each plant. The verdict of such a control depends on the floor chosen for it, which is why the decomposition is run over the full community.

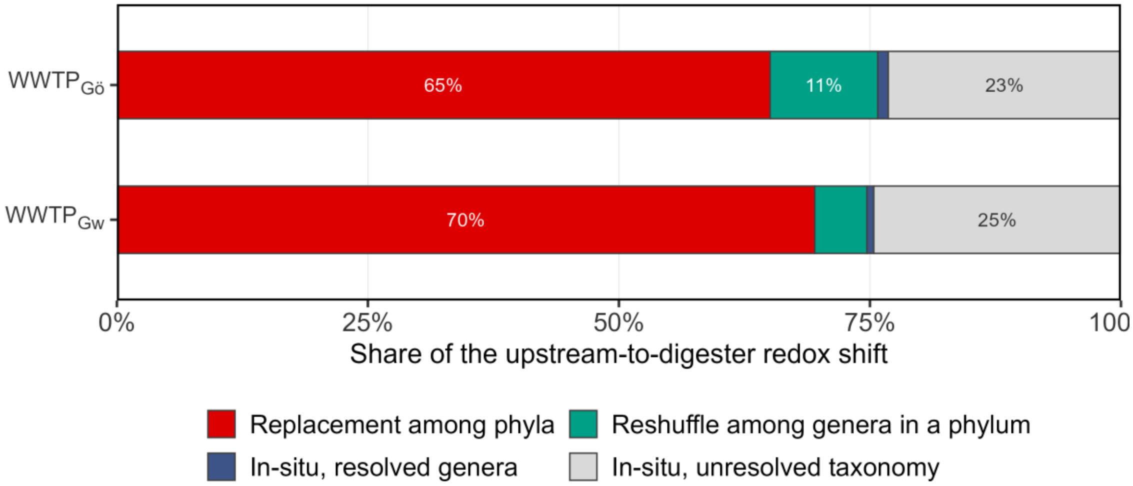


**Figure S5.** Exact decomposition of the upstream-to-digester shift in the community-weighted redox tier index. Horizontal bars give the percentage of the shift in each plant attributable to replacement between phyla, to reshuffling among genera within a phylum, and to lineages changing their mean tier in place. The portion of the in-place term carried by taxonomically unresolved bins is drawn in pale grey, approximated by the unresolved share of the within-genus term. The three terms are percentages of their own sum, which falls a little short of the total shift for the reason given in Section S1.3, and per-lineage terms are computed on the index centered on its mean.

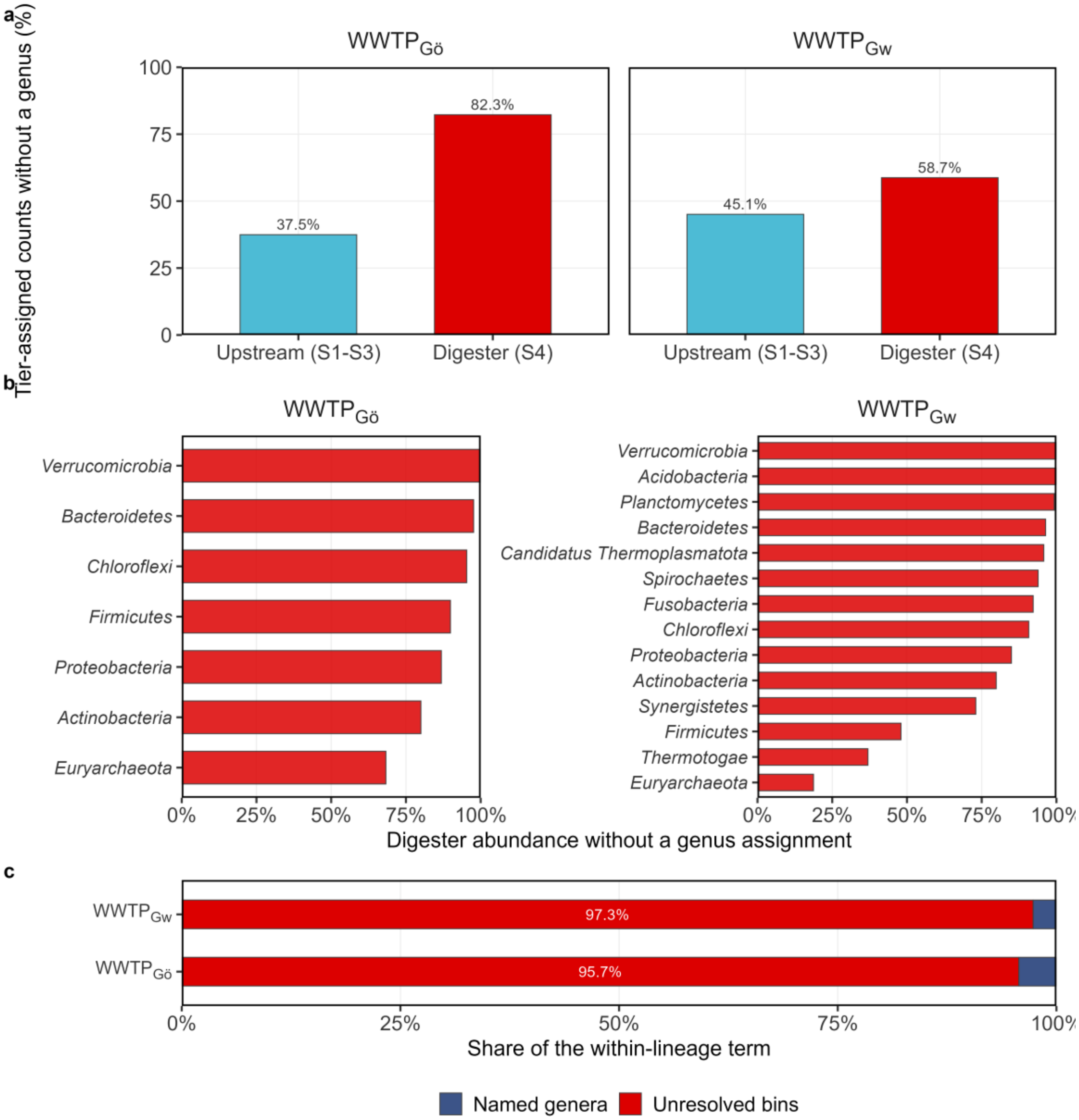


**Figure S6.** Taxonomic resolution behind the within-lineage term. (a) Percentage of tier-assigned counts without a genus assignment, upstream and in the digester, for both plants. (b) The same quantity by phylum in the digester. (c) Share of the within-lineage term of the decomposition that sits inside unresolved bins. Resolution bounds the interpretation of that term, which is reported as an upper bound for this reason.

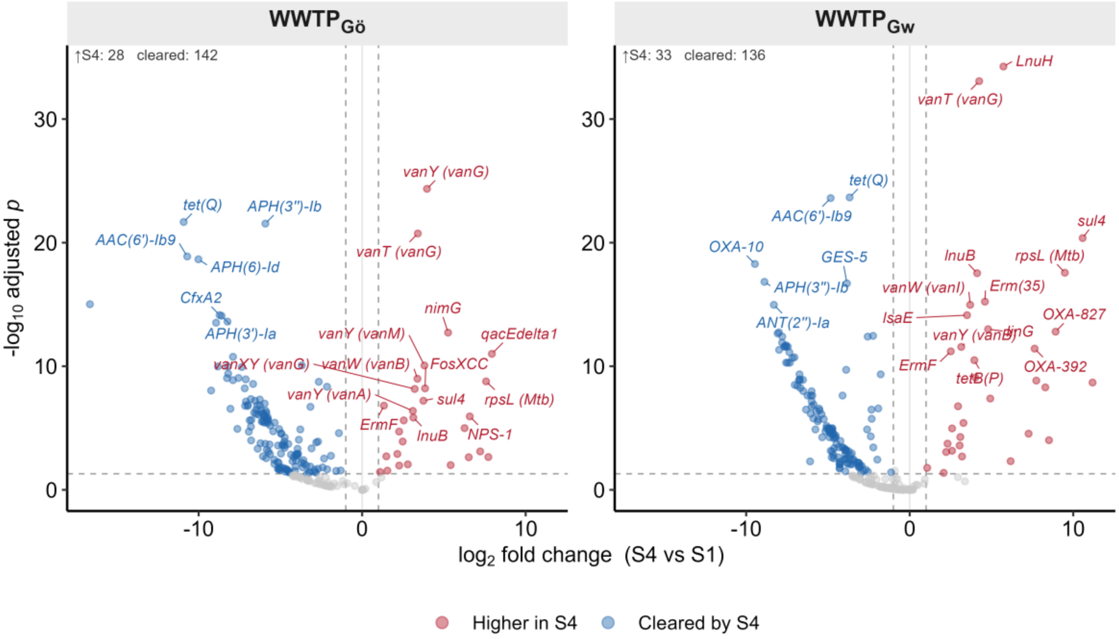


**Figure S7.** Gene-level change in the resistome between hospital effluent and the digester. Volcano plots of DESeq2 results for the S1 against S4 contrast in each plant, with log2 fold changes shrunk using ashr and plotted so that positive values indicate enrichment in the digester. Genes were called significant at Benjamini-Hochberg adjusted p below 0.05 with an absolute log2 fold change of at least one, giving 142 cleared and 28 enriched AROs in $WWTP_{Gö}$ and 136 and 33 in $WWTP_{Gw}$.

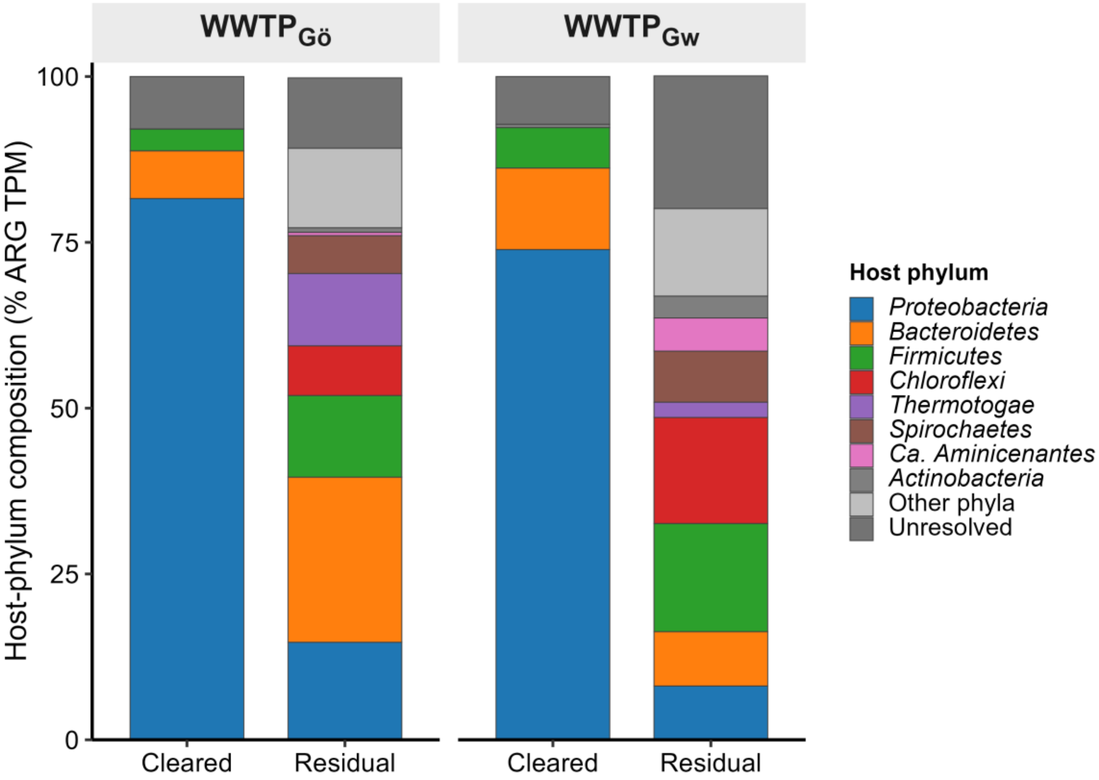


**Figure S8.** Host phylum of the cleared and residual resistome. Bars give the percentage of ARG abundance (TPM) carried by each host phylum within each fraction. These two fractions come from the DESeq2 contrasts directly and differ from the fractions defined in Section S1.6. Their definitions also differ from each other. The cleared fraction holds the AROs significantly higher at S1 in the S1 against S4 contrast at Benjamini-Hochberg adjusted p below 0.05 with no fold-change threshold, 142 in $WWTP_{Gö}$ and 137 in $WWTP_{Gw}$, scored on their host phyla at S1. The residual fraction holds the genes significantly higher in the digester in at least one upstream contrast, 34 and 41, scored at S4. Host phylum is taken from the taxonomy of the parent contig. The eight most abundant phyla are named, the remaining named phyla are pooled, and ARG abundance whose parent contig carries no phylum assignment is shown separately as unresolved.

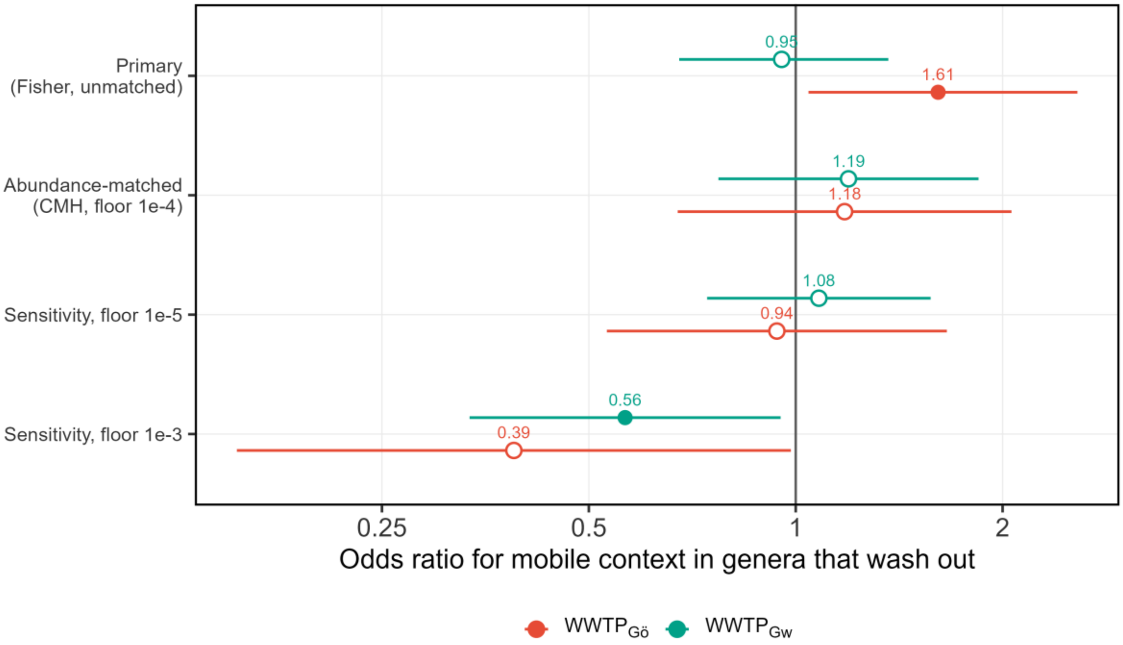


**Figure S9.** Mobile genetic context does not predict which host genera are removed. Odds ratios with 95% confidence intervals for mobile context among ARGs in genera that wash out at the digester, relative to genera that persist or arrive. Rows give the comparison fixed before analysis, the Cochran-Mantel-Haenszel estimate stratified on upstream abundance at the declared inclusion floor of 1e-4, and the two declared sensitivity floors of 1e-5 and 1e-3. Floors are shares of upstream orthologue-assigned counts, so 1e-4 is 0.01%. Open circles mark p greater than or equal to 0.05 and filled circles p below 0.05. Mobile context is a geNomad plasmid call, a mobileOG element gene within 5 kb, or an IntegronFinder element within 5 kb.
